# Increased plasma acyl ghrelin/LEAP2 ratio with low-calorie diet without/with Endobarrier device insertion in obesity/diabetes predicts weight regain

**DOI:** 10.64898/2026.12.07.26368752

**Authors:** Zemeihong Xu, Mimoza Emini, Raghav Bhargava, Madhawi Aldhwayan, Navpreet Chhina, Marcela Rodriguez Flores, Ghadah Aldubaikhi, Moaz Al Lababidi, Werd Al-Najim, Alexander D Miras, Aruchuna Ruban, Michael A Glaysher, Christina G Prechtl, James P Byrne, Julian P Teare, Anthony P Goldstone

**Author notes:** Corresponding author: Prof. Tony Goldstone, Room 2S5B, 2nd Floor Commonwealth Building, Division of Psychiatry, Department of Brain Sciences, Imperial College London, Hammersmith Hospital, Du Cane Road, London W12 0NN, UK.

## Abstract

Weight regain after diet-induced weight loss could be mediated by increases in orexigenic stomach-derived hormone acyl ghrelin (AG) and decreases in liver/foregut hormone, LEAP2, an endogenous AG receptor antagonist/inverse agonist. A systematic review of 12 papers examining prediction of weight regain after diet-induced weight loss by changes in plasma ghrelin found limited evidence for a causative relationship, but most studies only measured total ghrelin rather than AG, while LEAP2 was not examined. In a secondary analysis of a 2-year randomised controlled trial, adults with obesity and inadequately controlled type 2 diabetes received a low-calorie diet with standard medical management (SMM, n=29) without or with a duodenal-jejunal bypass liner (DJBL, n=35) removed at 50 weeks. Fasting plasma AG and AG/LEAP2 molar ratio increased in both groups, peaking at 26-50 weeks, with a greater AG/LEAP2 ratio in DJBL than SMM at 50 weeks (associated with their greater weight loss), which remained above baseline at 104 weeks. Increases in plasma AG and AG/LEAP2 correlated with improvements in body mass index, body fat, HbA1c, fasting plasma glucose and insulin resistance (HOMA-IR), but not with hunger or appetite ratings. Higher absolute fasting plasma AG and AG/LEAP2 ratio and lower absolute LEAP2 at 50 weeks, and greater increases in AG and AG/LEAP2 ratio from baseline to 50 weeks, predicted greater weight regain between 50 and 104 weeks, independent of age, sex, baseline BMI and group. LEAP2 analogues and other ghrelin receptor antagonists or inverse agonists may therefore help maintain diet-induced weight loss. Trial registration: ISRCTN30845205, www.isrctn.com.

**GRAPHCAL ABSTRACT:** 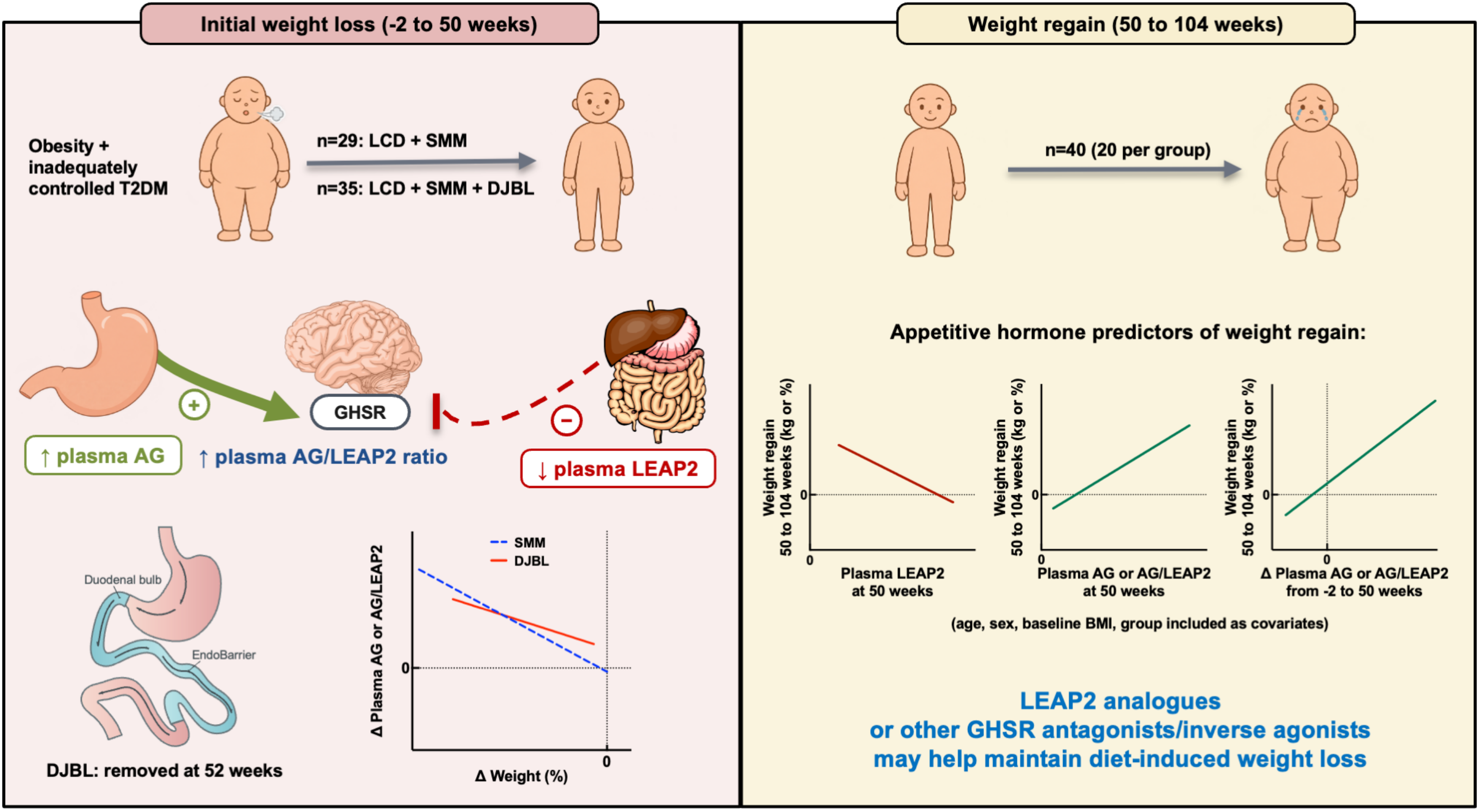

**ARTICLE HIGHLIGHTS:**

- The role for acyl ghrelin (AG) receptor signalling in human weight regain is uncertain; LEAP2 is an antagonist/inverse agonist at the AG receptor.
- A low-calorie diet for obesity/type 2 diabetes without/with insertion of a duodenal-jejunal bypass liner over 50 weeks, increased fasting plasma AG and AG/LEAP2 ratio, that correlated with weight loss and improved glucose metabolism.
- Greater absolute plasma AG and AG/LEAP2 at 50 weeks, and their increase from baseline to 50 weeks, correlated with weight regain over the following year.
- These findings support the potential of LEAP2-based therapies for weight-loss maintenance.

## INTRODUCTION

Obesity is a chronic, relapsing disease and leading cause of premature death and multi-morbidity. Dietary caloric restriction, bariatric surgery and pharmacotherapy all achieve clinically meaningful weight loss with variable durability. After low-calorie (LCD) and very low-calorie diets (VLCD), weight regain is common. In a meta-analysis of weight-loss trials with at least one year follow-up, a substantial proportion of lost weight is regained within two years (1). Identifying the appetitive hormonal factors contributing to weight regain is important for developing targeted strategies to support long-term weight-loss maintenance.

Ghrelin is a stomach-derived hormone whose acylated form, acyl ghrelin (AG), is a circulating orexigenic hormone. AG stimulates appetite and food intake through the growth hormone secretagogue receptor (GHSR) expressed in the vagus nerve, hypothalamus, brainstem and brain reward circuits (2). Negative energy balance from fasting or caloric restriction through LCD/VLCD raises plasma total ghrelin (TG) and AG, whereas food intake and obesity lower TG/AG (3–8).

In humans, evidence for a role of ghrelin and GHSR signalling in weight regain after dieting in overweight/obesity, or natural weight gain over time, is limited, with inconsistent correlations/associations reported with plasma ghrelin (9–22). However, most studies measured TG rather than AG, while AG sample collection did not always use protease inhibitors and acidification to prevent deacylation to desacyl ghrelin (DAG) (23–25), the major circulating ghrelin peptide, which does not activate GHSR. Whether fasting plasma AG specifically predicts weight regain after long-term dietary weight loss therefore remains unresolved.

Liver-expressed antimicrobial peptide 2 (LEAP2) is a peptide hormone secreted by liver, duodenum and jejunum (26,27). LEAP2 is a competitive antagonist of AG and inverse agonist at the constitutively active GHSR (27,28). Plasma LEAP2 is regulated reciprocally to AG, falling with fasting and weight loss, and rising with refeeding and weight gain (29,30). Intravenous LEAP2 administration reduces *ad libitum* food intake in men without and with obesity (31,32), postprandial increases in plasma LEAP2 correlate with postprandial attenuation of eating behaviour (33), and fasting plasma LEAP2 correlates inversely with hunger ratings in adults with overweight/obesity (34).

As plasma AG and LEAP2 act as opposing signals at the same receptor, the plasma AG/LEAP2 molar ratio may provide an integrated index of net GHSR orexigenic signalling, that has been linked to eating behaviour in humans and mice without/with obesity and dysregulated appetite in eating disorders (29,33,35–37). However, there is no published data on longitudinal changes in plasma AG/LEAP2 molar ratio with long-term dietary weight loss in humans, nor whether it predicts subsequent weight regain.

Duodenal-jejunal bypass liner (DJBL, Endobarrier^TM^) insertion is an endoscopic intervention whereby a 60-cm impermeable sleeve lines the proximal small bowel, excluding ingested food from contact with the duodenum and proximal jejunum, mimicking the foregut component of Roux-en-Y gastric bypass. In our randomised controlled trial in adults with obesity and inadequately controlled type 2 diabetes mellitus (T2DM), DJBL insertion in addition to standard medical management (SMM), including an LCD, produced greater weight loss than SMM alone at 26 and 50 weeks, a difference lost after device explant at 52 weeks (38–40). In a secondary analysis, fasting plasma LEAP2 fell over two years with SMM, correlating with weight loss and improved glucose metabolism, while the LEAP2 decrease was delayed and attenuated after DJBL insertion, potentially contributing to the greater weight loss (41). Plasma AG was not examined in that analysis. In the whole cohort (39,40), and in the sub-group with plasma LEAP2 measurements (41), there were improvements over time in fasting plasma glucose, HbA1c, HOMA-IR and serum triglycerides, that did not differ significantly between groups. In the whole cohort, fasting hunger and composite appetite ratings decreased from baseline only at 2 weeks across both groups (39), while in the sub-group with plasma LEAP2 measurements, fasting composite appetite significantly decreased only at 2 weeks in DJBL but not SMM alone group (41), but with no significant differences between groups.

The aims of the present study were to:

i. perform a systematic review of correlations/associations of plasma ghrelin after dietary caloric restriction with subsequent weight regain or natural weight change without dietary interventions in humans;
ii. examine whether weight loss via LCD without or with DJBL insertion increased fasting plasma AG and AG/LEAP2 molar ratio in adults with obesity/T2DM, and whether these correlated with changes in weight, body fat, glucose metabolism and appetite;
iii. determine whether changes in these hormone predicted subsequent weight regain.

## METHODS

### Systematic review

A systematic review was conducted to identify human studies reporting correlations/associations between plasma ghrelin and subsequent weight change after dieting or without interventions (**Supplementary Table S1 and Figure S1**).

### Study design and participants

This was a secondary analysis of functional neuroimaging and taste mechanistic sub-groups with available plasma AG measurements from a previous randomised, open-label controlled trial in adults with obesity [body mass index (BMI) 30-50 kg/m²] and inadequately controlled T2DM (HbA1c 58-97 mmol/mol, treated with oral glucose-lowering medication only) (38–40) (**Supplementary Figure S2 and Table S2**).

Participants were randomised to SMM alone, with LCD 1200-1500 kcal/day for women and 1500-1800 kcal/day for men, increased physical activity, and escalation of glucose-lowering medication, or additional DJBL insertion at 0 weeks, explanted at +52 weeks, with both groups followed until 104 weeks (38–40).

### Data collection

Data taken from visits at −2, 2, 26, 50 and 104 weeks included anthropometry and body composition by bio-electrical impedance analysis (38–40). Overnight fasting blood was collected into lithium heparin tubes (protease inhibitors aprotinin and AEBSF), with acidification for plasma AG, and stored at −80 °C (39). Plasma AG and LEAP2 were assayed in duplicate using commercial enzyme immunoassay kits (EZGRA-88K, Merck Millipore, MA, USA; EK-075-40, Phoenix Pharmaceuticals, CA, USA) according to the manufacturers’ instructions (29,41), with plasma LEAP2 results reported previously (41). Intra-plate and inter-plate coefficient of variations for AG were 6.8% and 15.3%. Plasma glucose, serum insulin and triglycerides, and HbA1c were measured by routine clinical laboratory assays (41). Homeostasis model assessment for insulin resistance (HOMA-IR) was calculated as [fasting glucose (mmol/L) x fasting insulin (mU/L)] / 22.5 (42).

### Statistical analysis

In the taste mechanistic sub-group, a sweet taste detection task was performed before blood sampling at −2, 2 and 26 weeks (40). Fasting plasma glucose, serum insulin, HOMA-IR and plasma LEAP2 were adjusted for sub-group to account for impact of tasting (and spitting out) the sweet solutions, and AG/LEAP2 molar ratio was calculated using sub-group-adjusted LEAP2 values, as previously described (41). Analysis examined if sweet taste group influenced fasting plasma AG by including sub-group as a between-participant factor for AG models.

Baseline characteristics were compared between SMM and DJBL groups using independent samples t-test, Mann-Whitney U-test or chi-square test (χ² statistic). Continuous variables are presented as mean ± SD if normally distributed, or median [interquartile range (IQR)].

Longitudinal changes were examined using linear mixed models (LMM) with weeks (-2, 2, 26, 50, 104) as within-participant factor and group (SMM, DJBL) as between-participant factor. Post-hoc pairwise comparisons used Fisher least significant difference (LSD) test to examine differences from the baseline visit (-2 weeks) within each group and between groups at each visit. Absolute plasma AG, AG/LEAP2 ratio, fasting plasma glucose, HOMA-IR and serum triglycerides were log10-transformed to meet normality. Normality of LMM residuals for each variable was assessed by the Shapiro-Wilk test, and non-parametric sensitivity analyses using the one-sample Wilcoxon signed-rank test for within-group comparisons and the Mann-Whitney U-test for between-group comparisons were performed where residuals violated the assumption of normality.

Correlations of absolute and changes in fasting plasma AG and AG/LEAP2 ratio with anthropometric, metabolic parameters, fasting hunger and appetite ratings were examined using separate LMMs for each covariate as a fixed effect, with participant as a random effect, conducted separately for SMM group over −2 to 104 weeks and DJBL group over -2 to 50 weeks.

To examine whether hormones predicted subsequent weight regain, multiple linear regression was performed in participants who had fasting hormone data at -2 and 50 weeks and weight measured at 50 and 104 weeks. Absolute or percentage weight change from 50 to 104 weeks was the dependent variable. Each regression model included age, sex, baseline BMI and group as co-variates. An interaction between group and each predictor was tested in all models and excluded if non-significant. Normality of model residuals was confirmed by the Shapiro-Wilk test. Models were also repeated separately within the SMM and DJBL groups.

Concurrent correlations between changes in hormones and weight between 50 and 104 weeks were also examined using LMMs, adjusted for age, sex and baseline BMI.

All analyses used IBM SPSS Statistics v31 and GraphPad Prism v11, with two-sided P<0.05 considered statistically significant.

## RESULTS

### Systematic review

2,051 records were identified, with 14 studies finally included (**Supplementary Figure S1**). Of the 14 included studies, 12 measured plasma total ghrelin (TG) and two plasma AG; 11 used LCD, one used VLCD, and two were observational cohorts without dietary intervention (**Table 1**). Six (50.0%) interventional studies found no significant correlation or association between fasting ghrelin and subsequent weight regain (13,14,16,18–20). Four (33.3%) interventional studies showed a negative correlation or association between fasting ghrelin and subsequent weight regain, including three with LCD, one with VLCD, three measuring TG (including one as ghrelin/leptin ratio), only one measuring AG (10,12,15,17). Only two (16.7%) interventional studies showed a positive correlation between fasting ghrelin and subsequent weight regain, both LCD, one each TG and AG (21,22). Neither of the natural history cohorts without dietary intervention found any significant correlation between TG and weight change over 4-5 years (9,11). Evidence that plasma AG predicts weight regain after dietary caloric restriction is therefore limited.

**Table 1.** Systematic review of studies examining correlations and associations between plasma ghrelin and subsequent weight regain after dieting or natural weight change including current study.

| **Reference number** | **Author** | **Year** | **PMID** | **Country** | **Hormone** | **Population** | **N** | **Sex** | **T2DM** | **Control group** | **Diet (kcal)** | **Duration intervention (mo)** | **Duration follow-up (mo)** | **Covariates** | **Independent variable** | **Ghrelin ↑ by intervention** | **% [Ghrelin] Δ post-pre intervention** | **Dependent variable** | **BMI/wt regain (%)** | **Summary ghrelin corr. / assoc. vs. Δwt** |
|---|---|---|---|---|---|---|---|---|---|---|---|---|---|---|---|---|---|---|---|---|
| **LCD** |  |  |  |  |  |  |  |  |  |  |  |  |  |  |  |  |  |  |  |  |
| 10 | Garcia | 2006 | 17062800 | USA | TG | OW/OB | 41 | F | 8 (32.7%) | Yes | LCD: -500 kcal/d<br>vs. Control: none | 12 | Δ 6-12 | o | TG 6mo | Yes | LCD: ~+19.5%<br>None: ~-2.5% | Δ BMI (%) 6-12 mo | LCD: ~-1.45%; None: ~+2.27% | LCD: -ve; None: o |
|  |  |  |  |  |  |  |  |  |  |  |  |  | Δ 0-12 | o | TG 6mo |  |  | Δ BMI (%) 0-12 mo | LCD: ~-10.08%; None: ~+0.84% | LCD: -ve; None: o |
| 12 | Crujeiras | 2010 | 20719836 | Spain | TG | OW/OB | 104 | FM | 0 (0%) | o | -500-600kcal/d | 1.9 | Δ 1.9-7.5 | o | TG 1.9mo | Yes | ~1.3% | Δ WLR (%) 1.9-7.5 mo | -0.37% | -ve |
|  |  |  |  |  |  |  |  |  |  |  |  |  | Δ 1.9-7.5 | o | Δ TG 1.9-7.5 mo |  |  | Δ WLR (%) 1.9-7.5 mo | -0.37% | (-ve) |
| 13 | Soni | 2011 | 21449093 | USA | TG | OW/OB | 188 | F | 0 (0%) | Yes | LCD1300 kcal/d<br>vs. Control: none | 18 | Δ 18-30 | o | Δ TG 0-18mo | Yes | ? | Δ wt 18-30 mo | All: -2.1 ± 4.7% | o |
| 14 | Crujeiras | 2014a | 24439241 | Spain | TG | OB | 73 | FM | ? | o | -500-600kcal/d,<br>HP/MC, MP/HC | 1.9 | Δ 2-6/8 | sex, diet | Δ %TG 0-1.9mo | Yes | WM: +29 ± 56%<br>WR: +27 ± 64% | Δ wt (%) 1.9-6 mo | WM: 5.5 ± 3.5%<br>WR: 2.2 ± 3.1% | WR vs. WM: → |
| 15 | Crujeiras | 2014b | 24497210 | Spain | TG | OW/OB | 88 | FM | 0 (0%) | o | -500-600kcal/d | 1.9 | Δ 1.9-7.5 | age, sex, baseline wt | TG/Leptin 1.9mo | TG/Leptin↑ | ? | Δ wt (%) 1.9-7.5 mo | WM: F: -5.6 ± 3.7%, M: -5.8 ± 4.5%<br>WR: F: 4.2 ± 4.0%, M: 5.9 ± 5.7% | WR vs. WM: F ↓, M ↓ |
| 16 | Neseliler | 2019 | 30344017 | Canada | TG | OB | 24 | FM | 0 (0%) | o | 1100-1400 kcal/d | 3 | Δ 3-24 | o | Δ TG 0-1mo | Yes | ~+3.7% | Δ wt (%) 3-24 mo | ? | o |
|  |  |  |  |  |  |  |  |  |  |  |  |  | Δ 1-3 | o | Δ TG 0-1mo |  |  | Δ wt (%) 1-3 mo | +3.8% | o |
| 18 | Thom | 2020 | 32020057 | UK | TG | OB | 14 | F | 0 (0%) | o | 825–853 kcal/d | 3-5 | Δ 6-24 | o | TG 3-5mo | Yes | ~+42% | Δ wt 6-24 mo | +6.1 ± 6.3 kg (~+6.8%) | o |
|  |  |  |  |  |  |  |  |  |  |  |  |  | Δ 6-24 | o | Δ TG 0 to 3-5mo | Yes | ~+42% | Δ wt 6-24 mo | +6.1 ± 6.3 kg (~+6.8%) | o |
| 19 | Rejeski | 2021 | 33526855 | USA | TG | OW/OB | 177 | FM | 38 (21.5%) | o | wt loss: 0.3kg/wk,<br>total 7-10% 0-6mo | 18 | Δ 6-18 | ? baseline wt | Δ TG 0-6mo | Yes | +20.2% | Δ wt 6-18 mo | +0.16 kg (~+0.2%) | o |
| 20 | Buso | 2021 | 33829034 | Australia | TG | OB | 68 | FM | 0 (0%) | o | 0-2mo 800 kcal/d,<br>2-36mo WM diet | 2+34 | Δ 2-36 | o | Δ TG 0-2mo | Yes | ~+28% | Δ wt 2-36 mo | ~+6.4% | o |
| 21 | Thom | 2021 | 33289256 | UK | TG | OB | 219 | FM | 219 (100%) | Yes | LCD: 825-853 kcal/d<br>vs. Control: none | 2.8-4.7 | Δ 12-24 | group | TG 12mo | Yes | LCD: ~+48%; None: ~+21% | Δ wt (%) 12-24 mo | LCD: 3.1 ± 5.6%; none: 2.1 ± 5.0% | **+ve** |
|  |  |  |  |  |  |  |  |  |  |  |  |  | Δ 12-24 | group | Δ TG 0-12mo |  |  | Δ wt (%) 12-24 mo | LCD: 3.1 ± 5.6%; none: 2.1 ± 5.0% | **+ve** |
| 22 | Lin | 2024 | 39418916 | China | AG | OW/OB | 139 | FM | 0 (0%) | o | F: -300 kcal/d;<br>M: 1600 kcal/d | 6 | Δ 6-12 | o | AG AUC<sub>0-2h</sub> (OGTT)<br>at 3mo | Yes | AG: ~+12%; AUC<sub>0-2h</sub>: ~+7% | Δ wt (%) 6-12 mo | ~+0.3% | **+ve** |
|  | Xu | 2026 | current | UK | AG | OB | 40 | FM | 40 (100%) | Yes | F: 1200-1500 kcal/d;<br>M: 1500-1800 kcal/d | 24 ±<br>DJBL insertion 0-12mo | Δ 12-24 | age, sex, baseline BMI, group | Δ AG 0-12 mo | Yes | All: +75.3 ± 80.8%<br>SMM: +59.1 ± 78.9%<br>DJBL: +91.5 ± 81.5% | Δ wt (%) 12-24 mo | All: 4.0 ± 5.3%<br>SMM: 1.5 ± 4.5%<br>DJBL: 6.5 ± 5.0% | **+ve** |
|  |  |  |  |  |  |  |  |  |  |  |  |  |  |  | AG 12 mo |  |  | Δ wt (%) 12-24 mo |  | **+ve** |
|  |  |  |  |  | AG/LEAP2 | OB | 40 | FM | 40 (100%) | Yes | F: 1200-1500 kcal/d;<br>M: 1500-1800 kcal/d | 24 ±<br>DJBL insertion 0-12mo | Δ 12-24 | age, sex, baseline BMI,<br>group | Δ AG/LEAP2 0-12 mo | Yes | All: +169.6 ± 211.5%<br>SMM: +118.7 ± 117.3%<br>DJBL: +220.5 ± 269.5% | Δ wt (%) 12-24 mo |  | **+ve** |
|  |  |  |  |  |  |  |  |  |  |  |  |  |  |  | AG/LEAP2 12 mo |  |  | Δ wt (%) 12-24 mo |  | **+ve** |
| **VLCD** |  |  |  |  |  |  |  |  |  |  |  |  |  |  |  |  |  |  |  |  |
| 17 | Nymo | 2019 | 31004405 | Norway | AG | OB | 36 | FM | 0 (0%) | o | F: 550 kcal/d;<br>M: 660 kcal/d | 1.9 | Δ 3-12 | age, sex, Δ wt 0-3mo | Δ %AG 0-3mo | Yes | ~+68% | Δ wt (%) 3-12mo | +2.3 ± 8.9% | **-ve** |
|  |  |  |  |  |  |  |  |  |  |  |  |  | Δ 3-12 | age, sex, Δ wt 0-3mo | Δ AG %AUC<sub>0-150min</sub> 0-3mo (600 kcal) | Yes | AUC<sub>0-150min</sub> ~+71% | Δ wt (%) 3-12mo | +2.3 ± 8.9% | **(-ve)** |
| **No intervention** |  |  |  |  |  |  |  |  |  |  |  |  |  |  |  |  |  |  |  |  |
| 9 | Langenberg | 2005 | 16236994 | USA | TG | NW/OW/OB | 1317 | FM | ? | o | n/a | n/a | 56.4 | age, sex, f/u duration,<br>pre-baseline wt | TG 0mo | n/a | n/a | Δ wt 0-56.4 mo | ? | o |
|  |  |  |  |  |  |  |  |  |  |  |  |  | 56.4 | age, sex, f/u duration,<br>pre-baseline wt | TG 0mo |  |  | Δ wt 0-56.4 mo slope | ? | o |
| 11 | Bennett | 2009 | 18624998 | Jamaica | TG | OW/OB | 384 | FM | 0 (0%) | o | n/a | n/a | 49.2 ± 10.8 | age, sex, baseline wt | TG 0mo | n/a | n/a | Δ wt 0-49.2 mo | 2.6 ± 5.5 kg | o |
|  |  |  |  |  |  |  |  |  |  |  |  |  | 49.2 ± 10.8 | age, sex, baseline wt | Δ TG 0-49.2mo |  |  |  |  | o |

Abbreviations: Δ, delta; (), trend, P=0.05-0.07; AG, acyl ghrelin; d, day; DJBL, duodenal-jejunal bypass liner; F, female; HC, high carbohydrate (CHO); HP, high protein; LCD, low-calorie diet; M, male; MC, moderate CHO; mo, month; MP, moderate protein; n/a, not applicable; NW, normal weight; o, no; OA, osteoarthritis; OB, obesity; OW, overweight; SMM, standard medical management; TG, total ghrelin; UK, United Kingdom; USA, United States of America; VLCD, very low-calorie diet; wk, week; WL, weight loss; WLR, weight loss regain; WM, weight maintenance; WR, weight regain; wt, weight.

### Participant demographics

In the Endobarrier study, 64 participants had fasting plasma AG samples available (SMM n=29, DJBL n=35). As in the whole cohort (39,40), and sub-group with plasma LEAP2 values available (41), in this sub-analysis of those with available plasma AG, baseline characteristics were similar between groups, apart from higher HbA1c and fasting plasma glucose in DJBL than SMM group (**Table 2**).

**Table 2.** Baseline participant characteristics.

|  |  |  |  |  | **SMM vs. DJBL** |  |
|  |  | **All** | **SMM** | **DJBL** | **statistics** | **P** |
|---|---|---|---|---|---|---|
| **N** |  | 64 | 29 | 35 |  |  |
| **Age (years)** | Mean ± SD | 52.1 ± 6.9 | 53.4 ± 6.1 | 51.1 ± 7.4 | t -1.35 | 0.180 |
|  | Range | 33.0 - 64.0 | 41.0 - 64.0 | 33.0 - 64.0 |  |  |
| **Female** | n (%) | 29 (45.3%) | 13 (44.8%) | 16 (45.7%) | χ<sup>2</sup> 0.01 | 0.943 |
| **White ethnicity** | n (%) | 46 (71.9%) | 20 (69.0%) | 26 (74.3%) | χ<sup>2</sup> 0.22 | 0.637 |
| **Weight (kg)** | Mean ± SD | 105.4 ± 17.2 | 101.6 ± 14.0 | 108.5 ± 19.1 | t 1.60 | 0.114 |
|  | Range | 66.1 - 153.3 | 66.1 - 132.0 | 73.0 - 153.3 |  |  |
| **BMI (kg/m<sup>2</sup>)** | Median [IQR] | 35.3 [32.5, 38.5] | 34.9 [32.0, 36.3] | 36.5 [32.9, 40.0] | U 618 | 0.138 |
|  | Range | 29.8 - 50.6 | 29.8 - 42.9 | 29.9 - 50.6 |  |  |
| **Body fat (%)** | Median [IQR] | 39.0 [31.2, 46.4] | 36.4 [30.4, 46.3] | 40.0 [33.9, 46.4] | U 523 | 0.535 |
|  | Range | 26.6 - 56.3 | 26.6 - 52.5 | 26.7 - 56.3 |  |  |
| **Type 2 diabetes mellitus** | n (%) | 64 (100%) | 29 (100%) | 35 (100%) |  |  |
| **HbA1c (mmol/mol)** | Median [IQR] | 70.0 [61.8, 82.2] | 64.0 [60.0, 73.0] | 77.0 [67.0, 85.0] | U 698 | **0.010\*** |
|  | Range | 58.0 - 95.0 | 58.0 - 89.0 | 58.0 - 95.0 |  |  |
| **Fasting plasma glucose (mmol/L)** | Mean ± SD | 8.8 ± 2.6 | 8.1 ± 2.0 | 9.4 ± 2.9 | t 2.14 | **0.037\*** |
|  | Range | 4.4 - 15.2 | 4.7 - 13.4 | 4.4 - 15.2 |  |  |
| **Fasting serum insulin (mU/L)** | Median [IQR] | 8.9 [6.6, 15.0] | 9.7 [7.8, 17.0] | 8.8 [6.0, 14.7] | U 406 | 0.313 |
|  | Range | -0.2 - 25.6 | -0.2 - 24.1 | 3.7 - 25.6 |  |  |
| **HOMA-IR** | Median [IQR] | 3.7 [2.8, 5.4] | 3.5 [2.5, 5.4] | 3.8 [2.9, 5.4] | U 506 | 0.705 |
|  | Range | -0.1 - 16.0 | -0.1 - 11.3 | 1.1 - 16.0 |  |  |
| **Fasting serum triglycerides (mmol/L)** | Median [IQR] | 1.6 [1.2, 2.3] | 1.6 [1.3, 2.2] | 1.6 [1.2, 2.3] | U 488 | 0.956 |
|  | Range | 0.6 - 17.2 | 0.7 - 4.2 | 0.6 - 17.2 |  |  |
| **Fasting plasma LEAP2 (ng/mL)** | Mean ± SD | 16.9 ± 4.7 | 17.5 ± 4.4 | 16.3 ± 4.9 | t -1.00 | 0.322 |
|  | Range | 8.3 - 29.7 | 9.3 - 24.9 | 8.3 - 29.7 |  |  |
|  |  |  |  |  | **SMM vs. DJBL** |  |
|  |  | **All** | **SMM** | **DJBL** | **statistics** | **P** |
| **Fasting plasma AG (pg/mL)** | Median [IQR] | 160.6 [109.5, 226.3] | 163.1 [110.5, 337.9] | 158.2 [112.8, 221.0] | U 490 | 0.819 |
|  | Range | 25.0 - 875.1 | 25.0 - 875.1 | 29.6 - 460.0 |  |  |
| **Fasting plasma AG/LEAP2 molar ratio** | Median [IQR] | 0.013 [0.009, 0.022] | 0.012 [0.009, 0.027] | 0.014 [0.010, 0.018] | U 543 | 0.639 |
|  | Range | 0.002 - 0.066 | 0.002 - 0.066 | 0.002 - 0.051 |  |  |

The participants were generally middle-aged, with slightly more men than women and the majority were of White Caucasian ethnicity. Continuous variables are denoted as mean ± SD if normally distributed, or median and interquartile range (IQR) if not normally distributed; categorical variables as n (%). Insulin resistance was calculated as HOMA-IR = fasting insulin (mU/L) × fasting glucose (mmol/L) / 22.5 (42). Plasma AG/LEAP2 molar ratio was calculated after conversion of AG (molecular weight 3314.9 g/mol) and LEAP2 (4561 g/mol) concentrations to pmol/L. To convert plasma glucose from mmol/L to mg/dL multiply by 18; to convert serum insulin from mU/L to pmol/L multiply by 6.94; to convert serum triglycerides from mmol/L to mg/dL multiply by 88.57; to convert HbA1c (mmol/mol) to (%) use the formula: % = (0.09148 x mmol/mol) + 2.15. P values in bold indicate statistical significance (P<0.05). \*P<0.05, \*\*P<0.01, \*\*\*P<0.005, \*\*\*\*P<0.001. Abbreviations: AG, acyl ghrelin; BMI, body mass index; DJBL, duodenal-jejunal bypass liner; HbA1c, glycated haemoglobin A1c; HOMA-IR, homeostasis model assessment for insulin resistance; IQR, interquartile range; SD, standard deviation; SMM, standard medical management; T2DM, type 2 diabetes mellitus.

### Longitudinal changes in anthropometry

As in the whole Endobarrier study cohort (39,40), and those with plasma LEAP2 values available (41), in this sub-analysis, there was a statistically significant weeks*group interaction for absolute and Δ weight, BMI and Δ percentage weight, but not for percentage body fat (**Figure 1; Supplementary Table S3**). In post-hoc analysis, both groups lost weight from baseline at all visits (mean ± SEM at 50 weeks: DJBL -11.37±0.77%, SMM - 7.67±0.79%), with greater percentage weight loss in DJBL than SMM group at 26 weeks (mean difference ± SE 2.08±1.05%, P=0.049) and 50 weeks (3.69±1.10%, P<0.001). Weight regain was significant from 50 to 104 weeks in DJBL group after device explant (+6.51±0.94%, P<0.001) but not in the SMM alone group (+1.31±0.95%, P=0.167) (**Figure 1B; Supplementary Table S4**). Percentage body fat decreased from baseline in both groups from 26 weeks onwards, with greater reduction in DJBL than SMM group only at 2 weeks (P=0.037) (**Figure 1C; Supplementary Table S4**).

**Figure 1.**
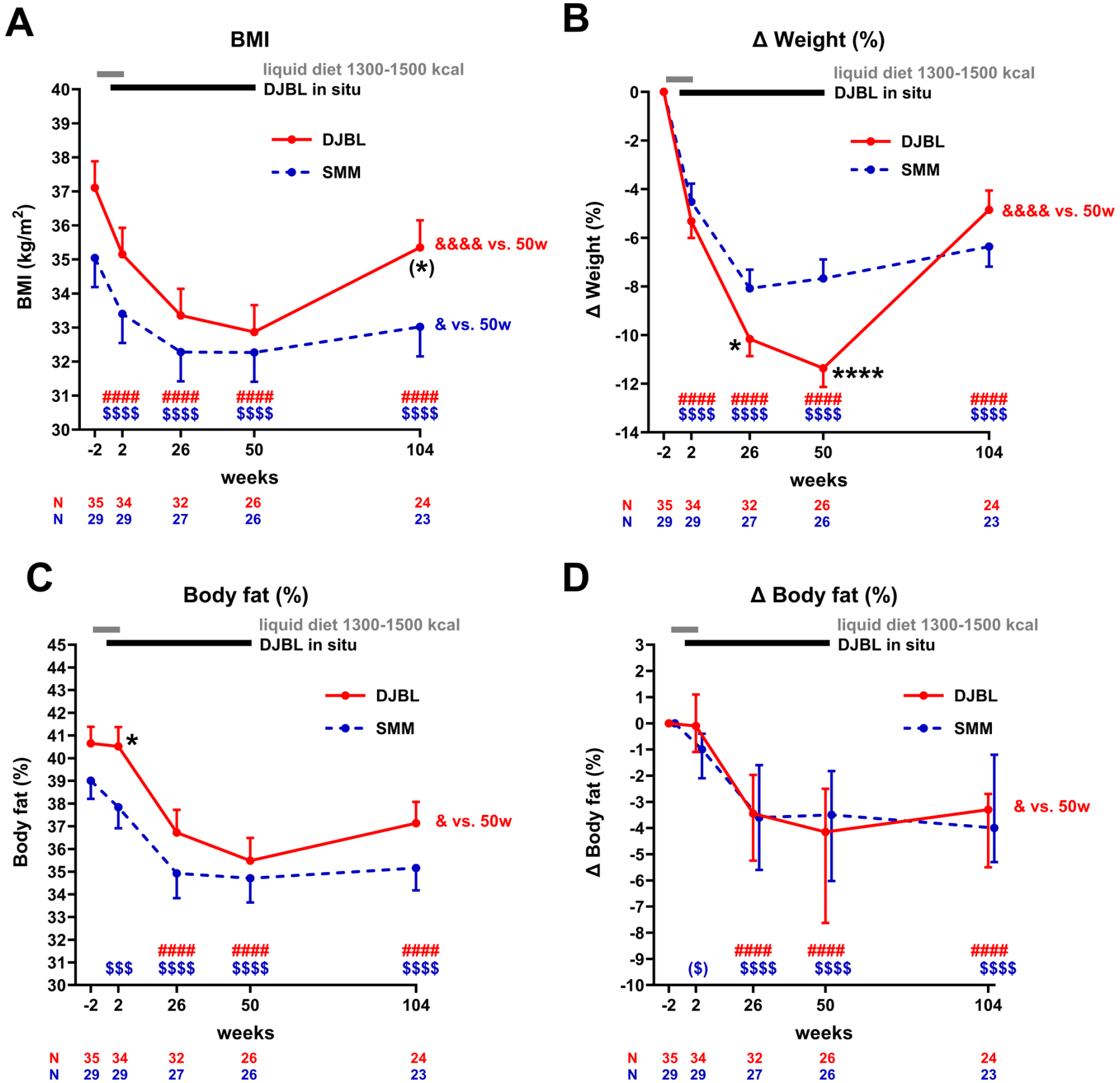
Longitudinal analysis of anthropometrics across visits. Longitudinal outcomes over -2 to 104 weeks for (A) absolute BMI, (B) Δ weight, (C) absolute body fat (%), (D) Δ body fat (%). Data shown as (A-C) mean ± SEM, (D) median ± IQR. Post-hoc Dunnet’s: DJBL vs. baseline: ^#^P=0.05-0.06, ^#^P<0,05, ^##^P<0.01, ^###^P<0.005, ^####^P<0.001; SMM vs. baseline: ^$^P=0.05-0.06, ^$^P<0.05, ^$$^P<0.01, ^$$$^ P<0.005, ^$$$$^P<0.001. Post-hoc Fisher LSD: DJBL 104 vs. 50 weeks: ^&^P=0.05-0.06, ^&^P<0.05, ^&&^P<0.01, ^&&&^P<0.005, ^&&&&^P<0.001; DJBL vs. SMM: ^(*)^P=0.05-0.06, *P<0.05, **P<0.01, ***P<0.005, ****P<0.001.

### Longitudinal changes in fasting plasma AG and AG/LEAP2 ratio

There was no significant main effect of, or interaction with, sweet taste detection task for plasma AG or AG/LEAP2 ratio, and so adjusted values were not needed in analyses (**Supplementary Table S5**).

There was a statistically significant weeks x group interaction for change in, but not absolute, plasma AG, but not for absolute or change in plasma AG/LEAP2 ratio (**Supplementary Table S3**).

Fasting plasma AG increased from baseline in both groups, with the largest increases at 26-50 weeks, with a greater increase in DJBL than SMM group at 2 weeks (mean difference ± SE +76.08±28.28 pg/mL, P=0.017) and at 50 weeks (+71.13±40.17 pg/mL, P=0.054) (**Figure 2AB; Supplementary Table S4 and S6**). Following DJBL explant, plasma AG fell in DJBL group between 50 and 104 weeks (-95.55±28.60 pg/mL, P<0.001).

**Figure 2.**
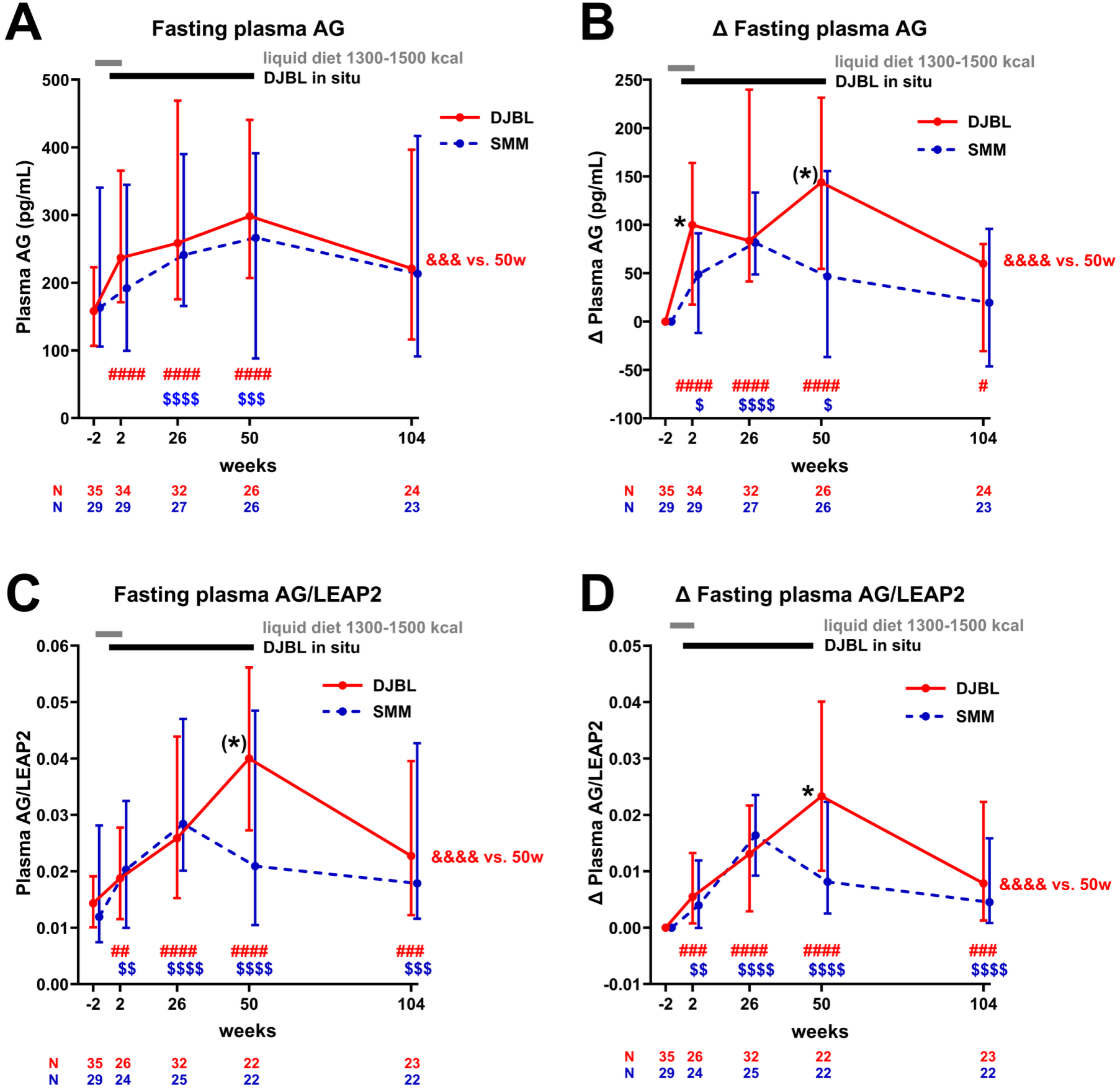
Longitudinal analysis of absolute and changes in fasting plasma acyl ghrelin and acyl ghrelin/LEAP2 molar ratio across visits. Longitudinal outcomes over -2 to 104 weeks for (A) absolute fasting plasma AG, (B) Δ fasting plasma AG, (C) absolute fasting plasma AG/LEAP2, (D) Δ fasting plasma AG/LEAP2. Data shown as median ± IQR. Post-hoc Dunnet’s: DJBL vs. baseline: ^#^P=0.05-0.06, ^#^P<0,05, ^##^P<0.01, ^###^P<0.005, ^####^P<0.001; SMM vs. baseline: ^$^P=0.05-0.06, ^$^P<0.05, ^$$^P<0.01, ^$$$^P<0.005, ^$$$$^P<0.001. Post-hoc Fisher LSD: DJBL 104 vs. 50 weeks: ^&^P=0.05-0.06, ^&^P<0.05, ^&&^P<0.01, ^&&&^P<0.005, ^&&&&^P<0.001; DJBL vs. SMM: ^(^*^)^P=0.05-0.06, *P<0.05, **P<0.01, ***P<0.005, ****P<0.001.

Fasting plasma AG/LEAP2 ratio also increased from baseline in both groups, with the largest increases at 26-50 weeks, with a greater increase in DJBL than SMM group at 50 weeks (mean difference ± SE +0.010±0.007, Mann-Whitney P=0.037) (**Figure 2CD; Supplementary Table S4 and S6**). After DJBL explant, AG/LEAP2 ratio fell significantly in DJBL group between 50 and 104 weeks, but remained significantly above baseline in both groups at 104 weeks (**Figure 2CD**).

### Correlations of plasma AG and AG/LEAP2 ratio with anthropometrics

In the SMM group over 104 weeks, absolute plasma AG was significantly negatively correlated with BMI and percentage body fat, and change in plasma AG was significantly negatively correlated with percentage change in weight and change in percentage body fat (**Figure 3A-D; Supplementary Table S7**). Similarly, significant negative correlations were seen in the DJBL group over 50 weeks for the same measures (**Figures 4A-D; Supplementary Table S8**).

**Figure 3.**
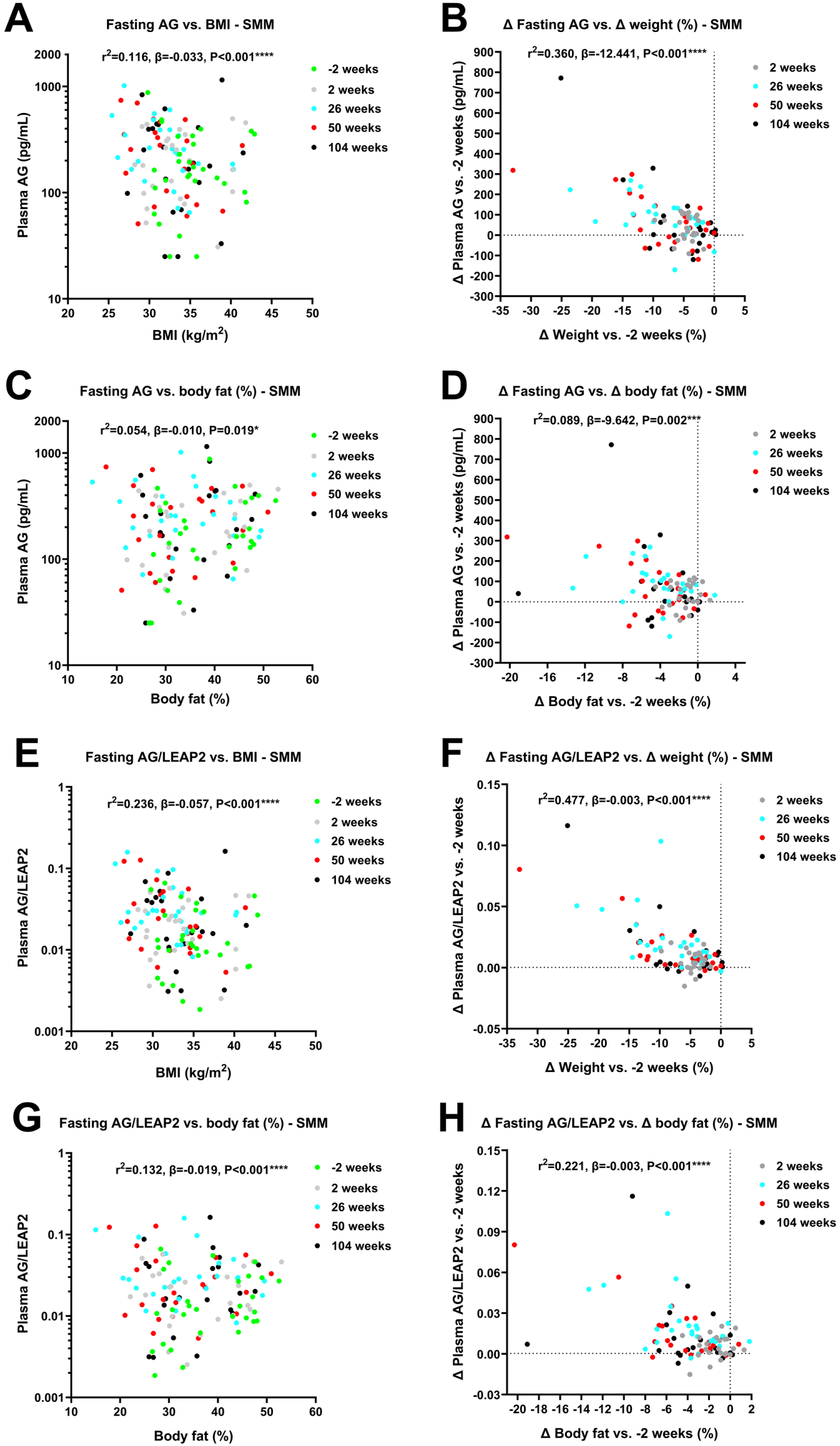
Relationships of absolute values and changes in fasting plasma acyl ghrelin and acyl ghrelin/LEAP2 molar ratio with anthropometrics in the SMM group. Relationships of (A,C,E,G) absolute (displayed on log10 y-axis) or (B,D,F,H) change from baseline (−2 weeks) in fasting plasma (A-D) AG and (E-H) AG/LEAP2 molar ratio with (A,E) BMI, (B,F) change in % weight, (C,G) absolute or (D,H) change in % body fat, across weeks -2, 2, 26, 50 and 104 in SMM group, by linear mixed models reporting pseudo r² and β: *P<0.05, **P<0.01, ***P<0.005, ****P<0.001.

**Figure 4.**
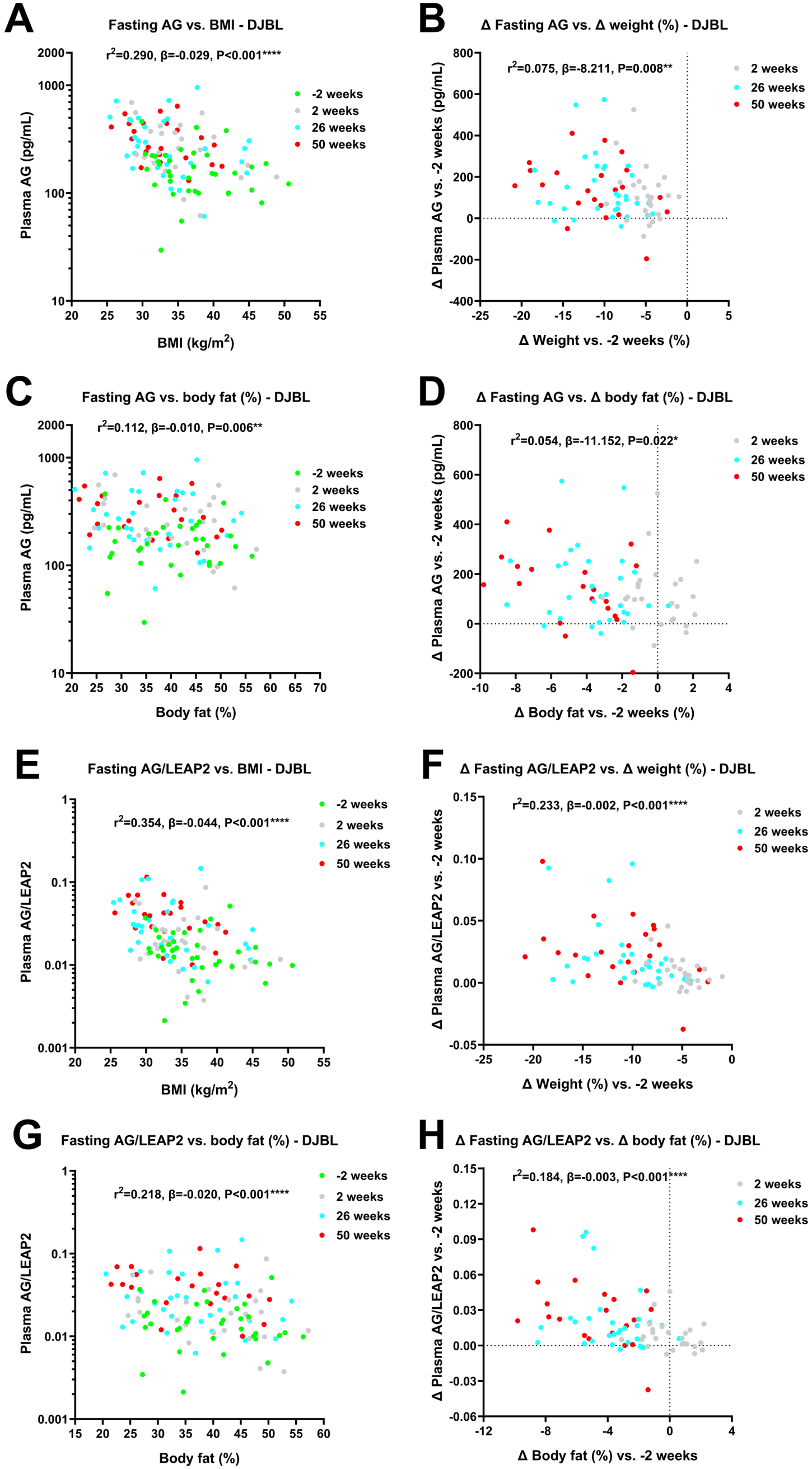
Relationships of absolute values and changes in fasting plasma acyl ghrelin and acyl ghrelin/LEAP2 molar ratio with anthropometrics in the DJBL group. Relationships of (A,C,E,G) absolute (displayed on log10 y-axis) or (B,D,F,H) change from baseline (−2 weeks) in fasting plasma (A-D) AG and (E-H) AG/LEAP2 molar ratio with (A,E) BMI, (B,F) change in % weight, (C,G) absolute or (D,H) change in % body fat, across weeks -2, 2, 26, 50 and 104 in SMM group, by linear mixed models reporting pseudo r² and β: *P<0.05, **P<0.01, ***P<0.005, ****P<0.001.

Similar negative correlations for plasma AG/LEAP2 ratio with BMI and percentage body fat were seen in both groups, with consistently higher r² than for AG alone (**Figures 3E-H and 4E-H; Supplementary Tables S7 and S8**).

### Correlations of plasma AG and AG/LEAP2 ratio with metabolic parameters

In the SMM group over 104 weeks, both absolute and changes in plasma AG and AG/LEAP2 ratio were significantly negatively correlated respectively with absolute and changes in fasting plasma glucose, HbA1c, HOMA-IR and serum triglycerides, apart from the change in AG with change in glucose and triglycerides, and change in AG/LEAP2 with change in HOMA-IR and triglycerides (**Supplementary Figures S3-S4 and Table S7**).

In the DJBL group over 50 weeks, both absolute and changes in plasma AG and AG/LEAP2 ratio were significantly negatively correlated respectively with absolute and changes in fasting plasma glucose, HbA1c, and HOMA-IR), apart from the change in AG with change in HOMA-IR, and change in AG/LEAP2 with change in glucose and HOMA-IR, with no significant correlations for triglycerides (**Supplementary Figures S5 and S6 and Table S8**).

### Correlations of plasma hormones with subsequent weight regain

Forty participants (n=20 each group) had weights and hormones available at both 50 and 104 weeks. Groups were comparable at baseline, but weight regain from 50 to 104 weeks was significantly greater in DJBL than SMM group (6.22±5.27 vs. 1.22±3.99 kg, mean difference ± SE 5.00±1.48 kg, P=0.002; 6.45±4.95 vs. 1.46±4.53%, difference 4.99±1.50%, P=0.002) (**Supplementary Table S9**).

Across both groups, lower absolute plasma LEAP2 at 50 weeks correlated significantly with greater weight regain (absolute or % increase) from 50 to 104 weeks (adjusting for age, sex, baseline BMI, group, P=0.012-0.022), but not the corelations with absolute and % change in plasma LEAP2 from −2 to 50 weeks (P=0.265-0.741) (**Table 3**).

**Table 3.** Fasting appetitive hormone predictors of weight change from weeks 50 to 104.

|  |  | **Weight change 50–104 weeks (kg)** |  |  |  |  |  |  |  | **Weight change 50–104 weeks (%)** |  |  |  |  |  |  |  |
| **Independent variable** | **Time (week)** | **β (95% CI)** | **Std β** | **adjusted R<sup>2</sup>** | **Hormone P** | **Age P** | **Female P** | **Baseline BMI P** | **DJBL group P** | **β (95% CI)** | **Std β** | **adjusted R<sup>2</sup>** | **Hormone P** | **Age P** | **Female P** | **Baseline BMI P** | **DJBL group P** |
|---|---|---|---|---|---|---|---|---|---|---|---|---|---|---|---|---|---|
| **LEAP2** | 50 | -0.344<br>(-0.634, -0.053) | -0.315 | 0.368 | **0.022\*** | 0.841 | 0.657 | **0.032** | **0.006** | -0.392<br>(-0.692, -0.092) | -0.356 | 0.342 | **0.012\*** | 0.850 | 0.412 | 0.142 | **0.005** |
| **Δ LEAP2** | −2 to 50 | -0.047<br>(-0.331, 0.238) | -0.046 | 0.263 | 0.741 | 0.876 | 0.889 | **0.029** | **0.008** | -0.076<br>(-0.374, 0.221) | -0.075 | 0.211 | 0.606 | 0.860 | 0.655 | 0.120 | **0.008** |
| **Δ LEAP2 (%)** | −2 to 50 | -0.024<br>(-0.073, 0.025) | -0.137 | 0.281 | 0.329 | 0.979 | 0.870 | **0.026** | **0.006** | -0.029<br>(-0.080, 0.023) | -0.162 | 0.234 | 0.265 | 0.960 | 0.626 | 0.113 | **0.006** |
| **AG** | 50 | 0.010<br>(0.001, 0.019) | 0.309 | 0.349 | **0.039\*** | 0.375 | 0.839 | **0.012** | **0.021** | 0.011<br>(0.001, 0.021) | 0.340 | 0.312 | **0.027\*** | 0.324 | 0.913 | 0.057 | **0.022** |
| **Δ AG** | −2 to 50 | 0.016<br>(0.006, 0.027) | 0.403 | 0.428 | **0.003\*\*\*** | 0.447 | 0.809 | **0.011** | **0.032** | 0.018<br>(0.008, 0.029) | 0.449 | 0.413 | **0.001\*\*\*** | 0.381 | 0.534 | 0.056 | **0.035** |
| **Δ AG (%)** | −2 to 50 | 0.026<br>(0.010, 0.043) | 0.403 | 0.434 | **0.003\*\*\*** | 0.738 | 0.574 | **0.008** | **0.022** | 0.028<br>(0.011, 0.045) | 0.428 | 0.400 | **0.002\*\*\*** | 0.692 | 0.350 | **0.048** | **0.023** |
| **AG/LEAP2** | 50 | 70.135<br>(19.528, 120.741) | 0.363 | 0.400 | **0.008\*\*** | 0.507 | 0.919 | **0.013** | **0.015** | 82.362<br>(30.882, 133.843) | 0.422 | 0.393 | **0.003\*\*\*** | 0.428 | 0.823 | 0.060 | **0.016** |
| **Δ AG/LEAP2** | −2 to 50 | 90.999<br>(34.308, 147.689) | 0.403 | 0.437 | **0.003\*\*\*** | 0.704 | 0.990 | **0.009** | **0.020** | 105.992<br>(48.748, 163.236) | 0.465 | 0.439 | **<0.001\*\*\*\*** | 0.638 | 0.731 | **0.045** | **0.021** |
| **Δ AG/LEAP2 (%)** | −2 to 50 | 0.006<br>(-0.001, 0.013) | 0.227 | 0.315 | 0.110 | 0.877 | 0.739 | **0.019** | **0.023** | 0.007<br>(-0.001, 0.014) | 0.268 | 0.280 | 0.068 | 0.841 | 0.490 | 0.084 | **0.026** |

Results are presented as unstandardised regression coefficients (β) with 95% confidence intervals (CI) and P values from multiple linear regression models, with each predictor entered individually after adjusting for age, sex, group (DJBL or SMM), and baseline BMI as covariates (N=40, 20 per group), with plasma LEAP2 in ng/mL, AG in pg/mL, and AG/LEAP2 as molar ratio as dependent variable, and weight change as dependent variable. Standardised β coefficients and adjusted R<sup>2</sup> are also reported. Baseline values are those measured at 50 weeks; within-trial changes (Δ) and percentage changes (Δ%) are calculated from week −2 to 50 weeks. Positive β values indicate that higher predictor values are associated with greater weight regain; negative values indicate association with greater weight loss. P values for individual covariates (age, sex, baseline BMI, group) are shown in the four additional columns to the right of each model. Normality of model residuals was confirmed by Shapiro-Wilk tests in all models (P=0.086-0.826). The interaction between group and each predictor variable was tested in all models; no statistically significant interactions were identified (P=0.182-0.994). P values in bold indicate statistical significance (P<0.05). For hormone predictor: \*P<0.05, \*\*P<0.01, \*\*\*P<0.005, \*\*\*\*P<0.001. Abbreviations: Δ, delta; AG, acyl ghrelin (pg/mL); BMI, body mass index; CI, confidence interval; DJBL, duodenal-jejunal bypass liner; SMM, standard medical management, Std. standardised.

Across both groups, higher absolute plasma AG at 50 weeks, and greater absolute and % increases in plasma AG, from −2 to 50 weeks correlated significantly with greater weight regain (absolute or % increase) from 50 to 104 weeks (P=0.001-0.039) (**Table 3**).

Similar results were seen for absolute plasma AG/LEAP2 ratio at 50 weeks and greater absolute increases in plasma AG/LEAP2 ratio from −2 to 50 weeks (P=0.001-0.008), though % increase in plasma AG/LEAP2 ratio showed only a trend (P=0.068-0.110) (**Table 3**).

Analyses in the DJBL and SMM groups separately are given in **Supplementary Tables S10-S11**.

### Concurrent correlations between plasma hormones and weight regain

In the DJBL, but not SMM, group, between 50 and 104 weeks, greater absolute (but not %) weight regain correlated significantly with greater decreases in plasma AG and AG/LEAP2 ratio, but not with increases in plasma LEAP2 (**Supplementary Table S12**).

### Correlations of plasma AG and AG/LEAP2 ratio with fasting hunger and appetite ratings

Absolute or changes in fasting hunger and appetite ratings did not correlate significantly with absolute or changes in fasting plasma AG or AG/LEAP2 ratio over 104 weeks in SMM group, nor over 50 weeks in DJBL group (**Supplementary Tables S13 and S14**).

## DISCUSSION

The principal findings from this longitudinal study in adults with obesity and inadequately controlled T2DM receiving LCD without/with DJBL insertion, were:

i. Fasting plasma AG and AG/LEAP2 ratio increased in both SMM and DJBL groups, peaking at 26-50 weeks alongside weight loss;
ii. Fasting plasma AG and AG/LEAP2 ratio decreased in the DJBL group between 50 and 104 weeks, after device explant, alongside significant weight regain;
iii. Plasma AG increased more at 2 weeks, and AG/LEAP2 ratio increased more at 50 weeks, in the DJBL than SMM group, the latter coincident with their greater weight loss;
iv. Absolute and changes in plasma AG and AG/LEAP2 ratio were inversely correlated with absolute and changes BMI, percentage body fat, fasting plasma glucose, HOMA-IR and HbA1c in both groups, with consistently stronger correlations for AG/LEAP2 ratio than AG alone;
v. Across both groups, higher plasma AG and AG/LEAP2 ratio and lower plasma LEAP2 at 50 weeks, and greater increases in AG and AG/LEAP2 ratio from −2 to 50 weeks, predicted greater weight regain between 50 and 104 weeks, after adjustment for age, sex, baseline BMI and group, with strongest correlations for AG/LEAP2 ratio.

The sustained increase in fasting plasma AG observed in this study adds to a consistent literature in which dietary weight loss, whether by LCD, VLCD or DJBL insertion, raises fasting and postprandial TG or AG in adults with obesity (3–8,43–45). Elevations in plasma TG persisted at least one year after an eight-week VLCD despite partial weight regain (8), and increases in AG lasted 1-2 years after VLCD (6,46). Similarly, DJBL insertion in adults with obesity/T2DM increased fasting TG and AG over 4 to 48 weeks, although prior DJBL studies have lacked a dietary weight loss control group, precluding attribution of the ghrelin response to the device itself versus concurrent caloric restriction (43–45). The present study extends these findings by including an LCD control group, with two-year follow-up of fasting AG, the biologically active form at GHSR, and shows that the AG response to LCD-induced weight loss is preserved even when the DJBL device excludes the proximal small bowel from contact with ingested food. The magnitude and timing of the AG increase were greatest between 26 and 50 weeks, coinciding with the nadir of body weight and fat mass in both groups, consistent with the well-established inverse relationship reported in prior studies (2,29).

In our previous analysis from this trial, fasting plasma LEAP2 fell over two years with SMM, with the fall delayed and attenuated after DJBL insertion; notably, LEAP2 did not rebound with weight regain after device explant, suggesting establishment of a new lower LEAP2 set point (41). The present analysis adds fasting AG measured over the same period. LEAP2 functions as a competitive antagonist and inverse agonist at GHSR (27,28). As an inverse agonist, LEAP2 suppresses the baseline signalling activity that GHSR maintains even without AG stimulation, indicating that a sustained fall in LEAP2 after weight loss would release this continuous suppression and permit increased GHSR activation. A sustained fall in LEAP2 after weight loss would therefore release this suppression, while the concurrent rise in AG increases agonist-driven receptor activation. The combined effect of these two reciprocal hormonal changes on GHSR signalling would be expected to exceed that of either change alone, providing a plausible mechanism linking diet-induced weight loss to persistent hunger and weight regain observed in animal models (47,48) and in human studies (8). This raises the possibility that the plasma AG/LEAP2 molar ratio is a more relevant determinant of weight change and eating behaviour than either hormone alone.

Despite its theoretical relevance, AG/LEAP2 ratio has not been examined longitudinally after weight loss in either animal or human studies. Our study provides such evidence over two-years of LCD-induced weight loss without/with DJBL insertion. Consistent with the changes in AG and LEAP2 individually, their molar ratio increased from baseline in both groups during the weight-loss phase and remained significantly above baseline after DJBL explant and at the end of the two-year follow-up, suggesting that the orexigenic drive at GHSR remains persistently elevated after weight loss. Absolute and changes in plasma AG/LEAP2 ratio showed consistently stronger associations with body composition, insulin resistance and glycaemic control than AG alone, suggesting that the balance between AG and LEAP2 at GHSR may more closely reflect the metabolic state than AG in isolation. This is consistent with previous cross-sectional evidence linking the AG/LEAP2 ratio to eating behaviour in adults without obesity (33) and to dysregulated appetite in eating disorders (35).

The systematic review identified inconsistent correlations between ghrelin and weight (re)gain across 14 studies, likely reflecting the predominant use of TG rather than AG, differences in plasma sample handling, and demographic/clinical/sample size differences. Only two studies found positive relationships between increases in plasma ghrelin and subsequent weight regain, as found with plasma AG in the current study. In a post-hoc analysis of the DiRECT diabetes remission trial including standard and intensive lifestyle management, greater increases in fasting TG over the first year, and higher TG at 12 months, predicted subsequent weight regain in adults with T2DM (21). Similarly, in a caloric restriction trial in adults with prediabetes, greater early increases in fasting AG correlated with subsequent weight regain, although this was attenuated after adjustment for the magnitude of weight loss (22). In a high-fat diet-induced obesity (DIO) mouse model, weight regain after relaxation of calorie restriction leads is attenuated by ghrelin (*Ghrl*) gene knockout, implicating ghrelin signalling in weight regain (47). Consistent with this, DIO mice remained hyperphagic for at least a month after being weight-matched to lean controls by calorie restriction, indicating that the orexigenic drive persists well after the cessation of caloric restriction (48).

The current study extends these findings by showing negative correlations of absolute plasma LEAP2 and positive correlations of absolute and increases in plasma AG/LEAP2 ratio, with weight regain, the latter beings similar to or stronger than for either hormone alone. Changes in other appetite-related hormones may also contribute to weight regain; for example, in the DiRECT trial, a greater fall in fasting plasma leptin over 12 months predicted greater weight regain over the subsequent year (21).

Strengths of this study include examination of the longitudinal changes in fasting plasma AG and AG/LEAP2 molar ratio during diet-induced weight loss without/with temporary DJBL insertion, and subsequent weight regain over two years. Fasting plasma AG was measured using appropriate pre-analytical conditions with protease inhibitors and acidification to prevent deacylation of AG to DAG (23–25), addressing a key methodological limitation of one previous study measuring AG (22). The randomised design with a SMM alone comparator group allowed direct comparison of hormonal trajectories without and with DJBL insertion, and prediction analyses incorporated relevant covariates including age, sex, baseline BMI and group.

However, several limitations should be acknowledged. The sample size was modest, and the exclusion of some participants due to missing sample data reduced statistical power in the prediction analysis. This was a secondary analysis of an open-label clinical trial that was not designed or powered to test hormonal prediction of weight regain. All participants had inadequately controlled T2DM and obesity, and generalisability to populations without diabetes or with lower BMI is not established. Finally, SMM for both groups included LCD, increased physical activity and adjustment of T2DM medications, with the latter potentially affecting weight loss/regain. However, none in the SMM group and only 2.7-10.8% in DJBL group received GLP-1 analogues at 26-104 weeks (41).

Future prospective studies should examine the effects of LCD and/or VLCD in overweight and obesity without T2DM to provide further data on longitudinal changes in plasma AG and AG/LEAP2 ratio after dietary weight loss, and their ability to predict weight regain.

In conclusion, LCD-induced weight loss without or with DJBL insertion in adults with obesity and inadequately controlled T2DM produced long-term increases in fasting plasma AG and AG/LEAP2 ratio sustained over 1-2 years, with no establishment of a new hormonal set-point, that correlated with improvements in BMI, body composition and glucose metabolism. Lower absolute plasma LEAP2, and greater increases in plasma AG and AG/LEAP2 ratio, after weight loss at 50 weeks correlated with weight regain over the following year.

LEAP2 analogues, and other GHSR antagonists or inverse agonists, may therefore be potential therapeutic targets for weight-loss maintenance in obesity, supporting dietary interventions for weight loss, or after cessation of weight loss drugs such as GLP-1/GIP analogues, as has been suggested in pre-clinical models (49).

## ACKNOWLEDGEMENTS

We thank the authors of the original papers from the Department of Surgery and Cancer, Department of Metabolism, Digestion and Reproduction, and Department of Brain Sciences, Imperial College London, and Division of Surgery, University Hospital Southampton NHS Foundation Trust, Southampton, UK, who performed the original clinical trial (38–40). We thank staff at the NIHR Imperial Clinical Research Facility, Imperial College Healthcare NHS Trust, Hammersmith Hospital, London, and NIHR Southampton Clinical Research Facility, University Hospital Southampton NHS Foundation Trust, UK. We thank Departments of Clinical Biochemistry at Imperial College Healthcare NHS Trust, London, and University Hospital Southampton NHS Foundation Trust, Southampton, for performing routine clinical blood assays, Synnovis Ltd. Kings College Healthcare NHS Trust for performing AG assays, and Phoenix Pharmaceuticals Inc., CA, USA for performing the plasma LEAP2 assay.

This research was funded by the UK Research Institute (UKRI) Medical Research Council (MRC) Population and Systems Medicine Board (PSMB) project grant to APG (MR/T017279/1), and National Institute for Health Research (NIHR) and MRC Efficacy and Mechanism Evaluation Programme grant to JPT (12/10/04). The duodenal-jejunal bypass liner (Endobarrier) devices and nutritional supplements were kindly provided free of charge by GI Dynamics Inc. and Nutricia Advanced Medical Nutrition respectively. Infrastructure support was provided by the NIHR Imperial Biomedical Research Centre and the NIHR Imperial Clinical Research Facility, London, and NIHR Southampton Biomedical Research Centre UK and NIHR Southampton Clinical Research Facility, Southampton, UK. The views expressed are those of the author(s) and not necessarily those of the National Health Service (NHS), the NIHR or the Department of Health and Social Care (DHSC).

For the purpose of open access, the authors have applied a Creative Commons Attribution (CC-BY) licence to any author accepted manuscript version arising.

## CONTRIBUTIONS

Conceptualisation: APG; Data curation: APG; Formal analysis: ZX, APG; Funding acquisition: JPT, APG; Investigation: ZX, ME, RB, MA, NC, MRF, GA, MAL, WA, ADM, AR, MAG, CGP, JBB, JPT, APG; Methodology: ZX, ME, RB, JPB, JPT, APG; Project administration: CGP, JPB, JPT, APG; Resources: CGP, JPB, JPT, APG; Software: APG; Supervision: JPB, JPT, APG; Visualisation: ZX, APG; Writing - original draft preparation: ZX, APG; Writing - review & editing: all authors.

## DATA AVAILABILITY

Data generated during and/or analysed for this study are available from the corresponding author on reasonable request.

