## Supplementary Material for "Increased plasma acyl ghrelin/LEAP2 ratio with low-calorie diet without/with Endobarrier device insertion in obesity/diabetes predicts weight regain"

**SUPPLEMENTARY FIGURES ... 3**

- Supplementary Figure S1. PRISMA flow diagram for systematic review of associations between plasma ghrelin and weight regain after dietary caloric restriction or no intervention. ... 3
- Supplementary Figure S2. Study design outline for Endobarrier randomised controlled trial. ... 4
- Supplementary Figure S3. Relationships between absolute or changes in fasting plasma acyl ghrelin and metabolic parameters across visits in SMM group. ... 5
- Supplementary Figure S4. Relationships between absolute or changes in fasting plasma acyl ghrelin/LEAP2 ratio and metabolic parameters across visits in SMM group. ... 6
- Supplementary Figure S5. Relationships between absolute or changes in fasting plasma acyl ghrelin and metabolic parameters across visits in DJBL group. ... 7
- Supplementary Figure S6. Relationships between absolute or changes in fasting plasma acyl ghrelin/LEAP2 ratio and metabolic parameters across visits in DJBL group. ... 8

**SUPPLEMENTARY TABLES ... 9**

- Supplementary Table S1. Systematic review search strategy and eligibility criteria. ... 9
- Supplementary Table S2. Endobarrier clinical trial inclusion and exclusion criteria. ... 11
- Supplementary Table S3. Effects of visit and group on anthropometrics and hormones across SMM and DJBL groups. ... 12
- Supplementary Table S4. Post-hoc comparisons of anthropometric and hormonal parameters within and between SMM and DJBL groups. ... 14
- Supplementary Table S5. Lack of effect of sweet taste task on fasting plasma acyl ghrelin and AG/LEAP2 molar ratio across SMM and DJBL groups. ... 15
- Supplementary Table S6. Non-parametric sensitivity analysis for variables with non-normal linear mixed model residuals in SMM and DJBL groups. ... 16
- Supplementary Table S7. Influence of body composition and glucose metabolism on fasting plasma AG and AG/LEAP2 ratio across visits in SMM group. ... 17
- Supplementary Table S8. Influence of body composition and glucose metabolism on fasting plasma AG and AG/LEAP2 ratio across visits in DJBL group. ... 18
- Supplementary Table S9. Participant characteristics at baseline and 50 week visits for weight regain prediction cohort. ... 19
- Supplementary Table S10. Fasting hormonal predictors of weight change from weeks 50 to 104 in DJBL group. ... 21
- Supplementary Table S11. Fasting hormonal predictors of weight change from week 50 to 104 in SMM group. ... 22
- Supplementary Table S12. Concurrent relationships between hormonal and weight changes from week 50 to 104 in SMM and DJBL groups. ... 23
- Supplementary Table S13. Relationships of fasting hunger and appetite ratings with fasting plasma AG and AG/LEAP2 ratio in SMM group. ... 24
- Supplementary Table S14. Relationships of fasting hunger and appetite ratings with fasting plasma AG and AG/LEAP2 ratio in DJBL group. ... 25

### SUPPLEMENTARY FIGURES

**Supplementary Figure S1. PRISMA flow diagram for systematic review of associations between plasma ghrelin and weight regain after dietary caloric restriction or no intervention.**

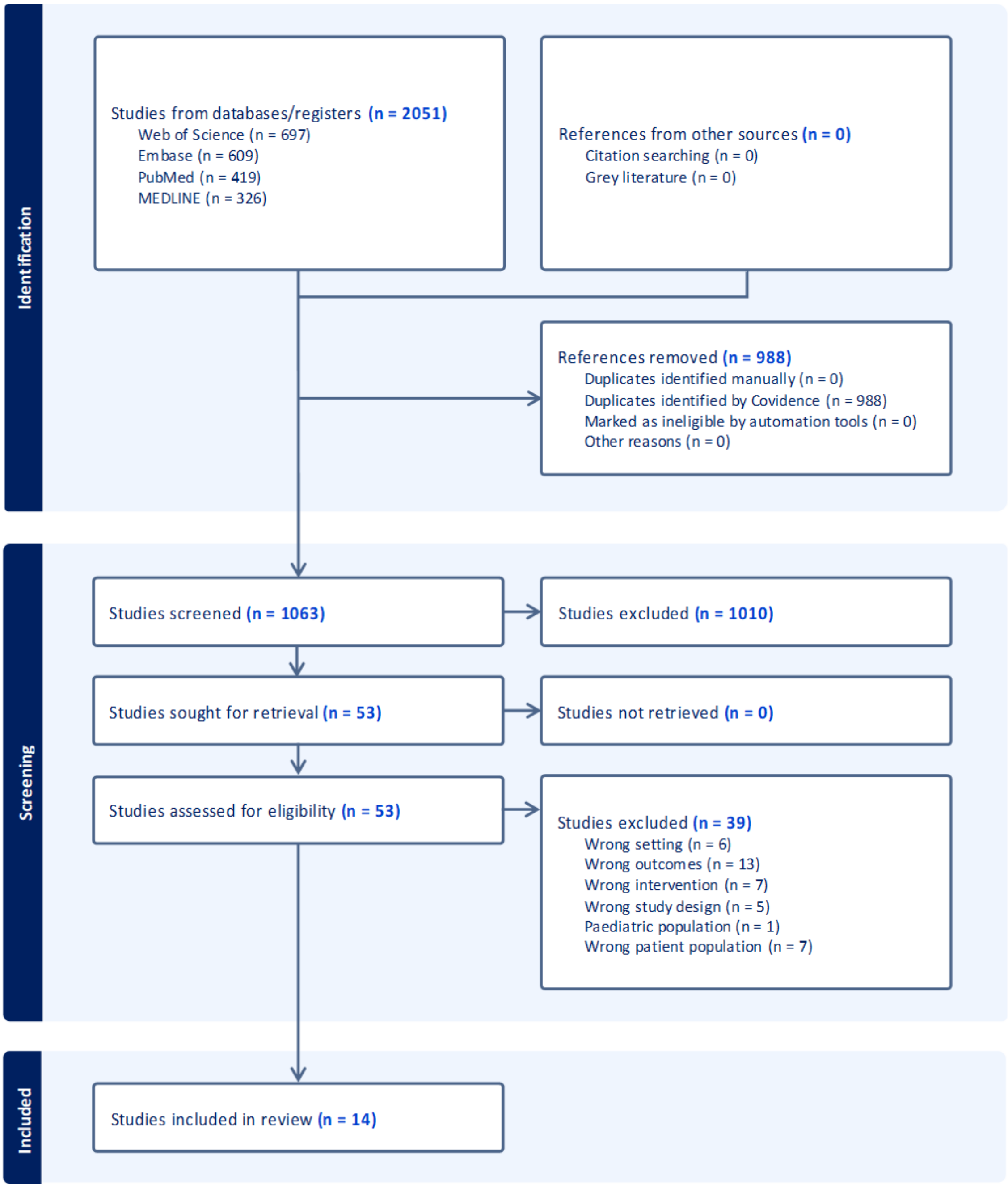

Duplicates removed prior to title/abstract screening, followed by full-text assessment for eligibility against pre-specified inclusion criteria. Reasons for exclusion at full-text stage are given.

**Supplementary Figure S2. Study design outline for Endobarrier randomised controlled trial.**

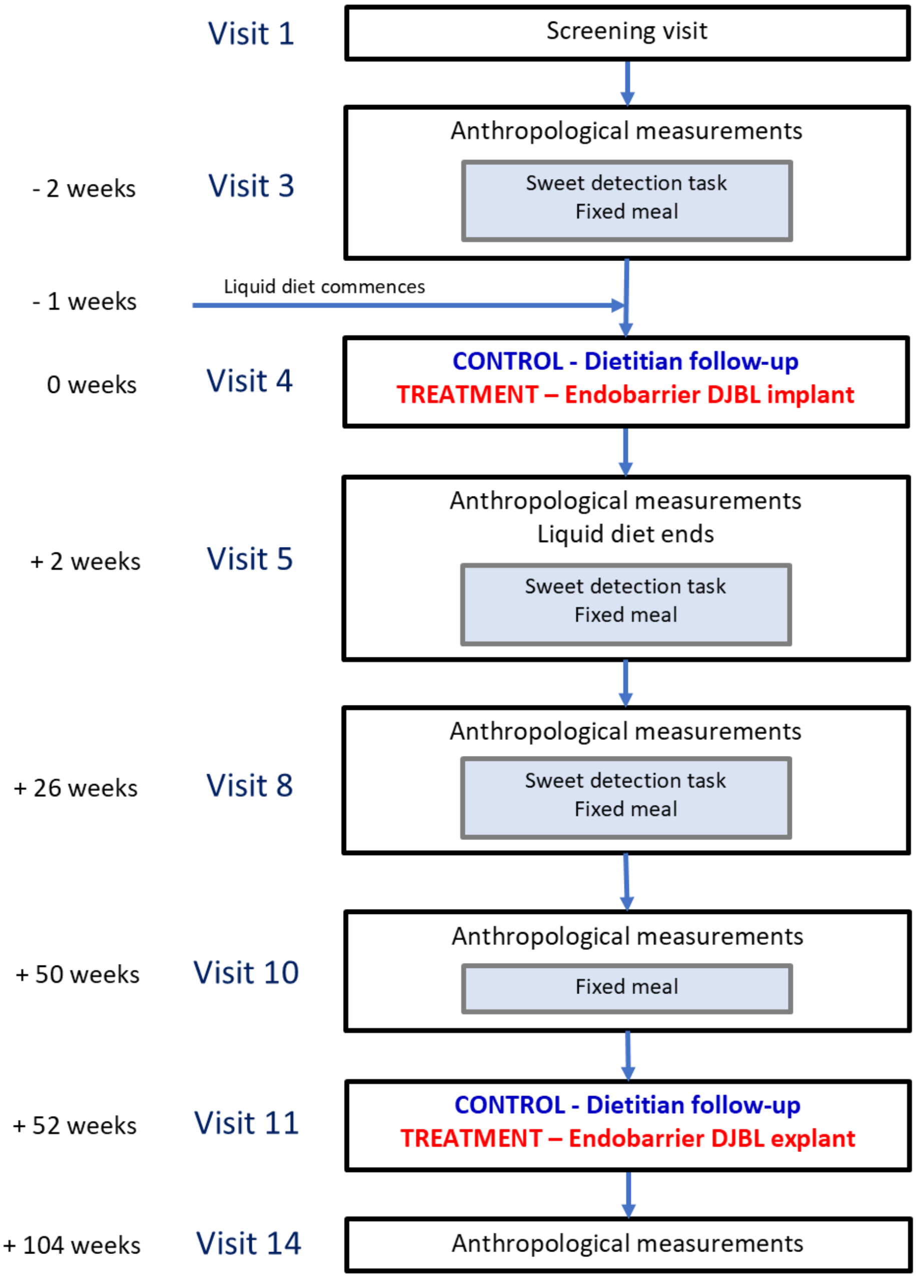

Participants were randomised to standard medical management (SMM) without or with duodenal-jejunal bypass liner (DJBL) insertion. Fasting blood samples and anthropometric measurements were obtained at weeks −2, 2, 26, 50 and 104, and post-prandial blood samples at weeks -2, 2, 26 and 50 weeks. All participants received a 1300 kcal (women) or 1500 kcal (men) liquid diet from −1 to +2 weeks only. The study was approved by the NHS Research Ethics Committee London-Fulham (REC 14/LO/0871) and conducted in accordance with the Declaration of Helsinki. Trial registration: ISRCTN30845205, www.isrctn.com. All participants gave written informed consent. The present analysis included only participants from the functional neuroimaging and taste mechanistic subgroups who had fasting plasma AG measurements available at baseline and at ≥1 follow-up visit. Adapted from: Glaysher MA et al. BMJ Open 7:e018598, 2017 (38).

### Supplementary Figure S3. Relationships between absolute or changes in fasting plasma acyl ghrelin and metabolic parameters across visits in SMM group.

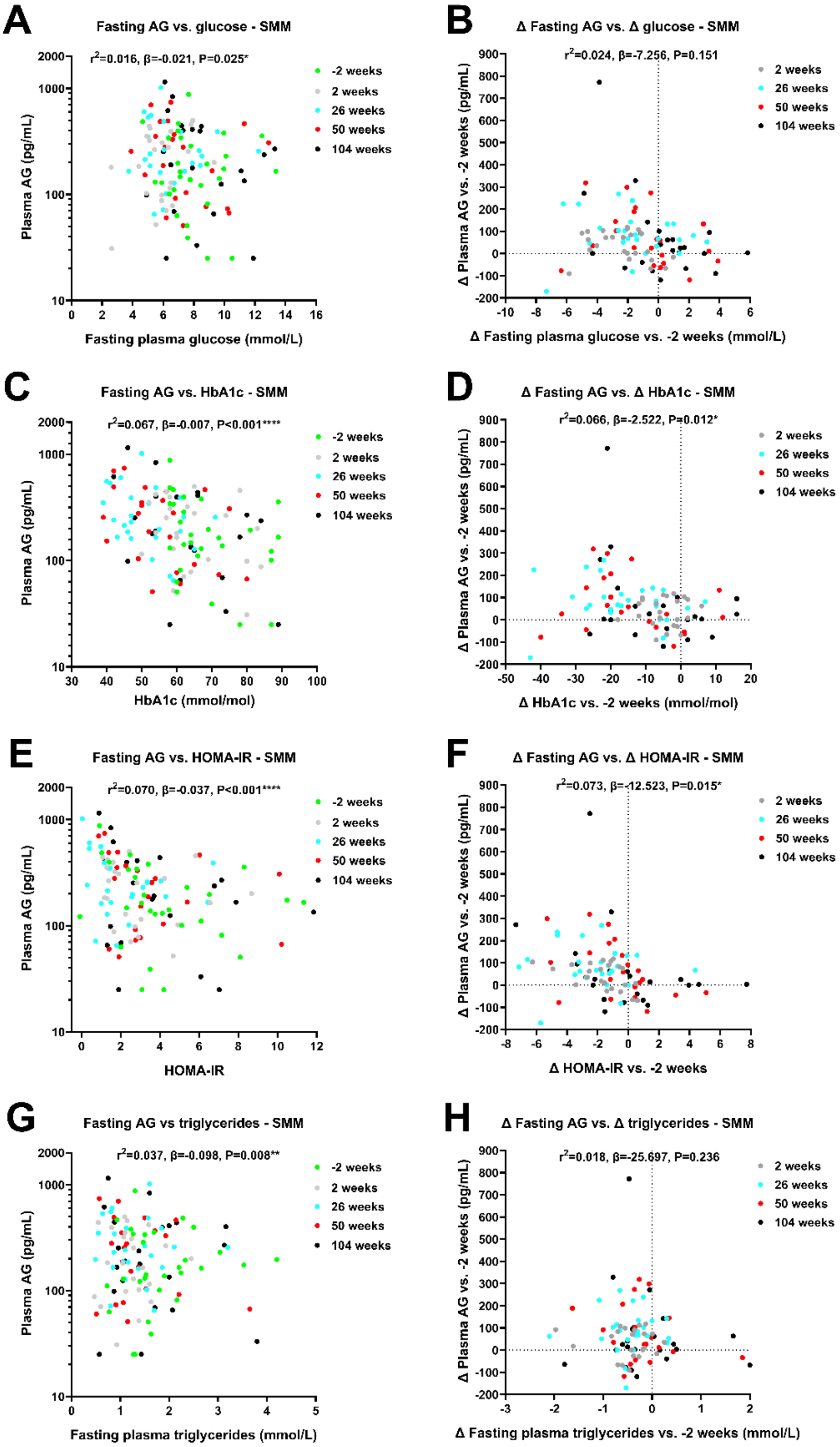

Relationships of (A,C,E,G) absolute (displayed on log10 y-axis) or (B,D,F,H) change from baseline (-2 weeks) in fasting plasma AG with (A,C,E,G) absolute or (B,D,F,H) change from baseline in (A,B) plasma glucose, (C,D) HbA1c, (E,F) HOMA-IR, (G,H) serum triglycerides, across weeks -2, 2, 26, 50 and 104 in SMM group, by linear mixed models reporting pseudo $r^2$ and $\beta$: *$P<0.05$, **$P<0.01$, ***$P<0.005$, ****$P<0.001$.

### Supplementary Figure S4. Relationships between absolute or changes in fasting plasma acyl ghrelin/LEAP2 ratio and metabolic parameters across visits in SMM group.

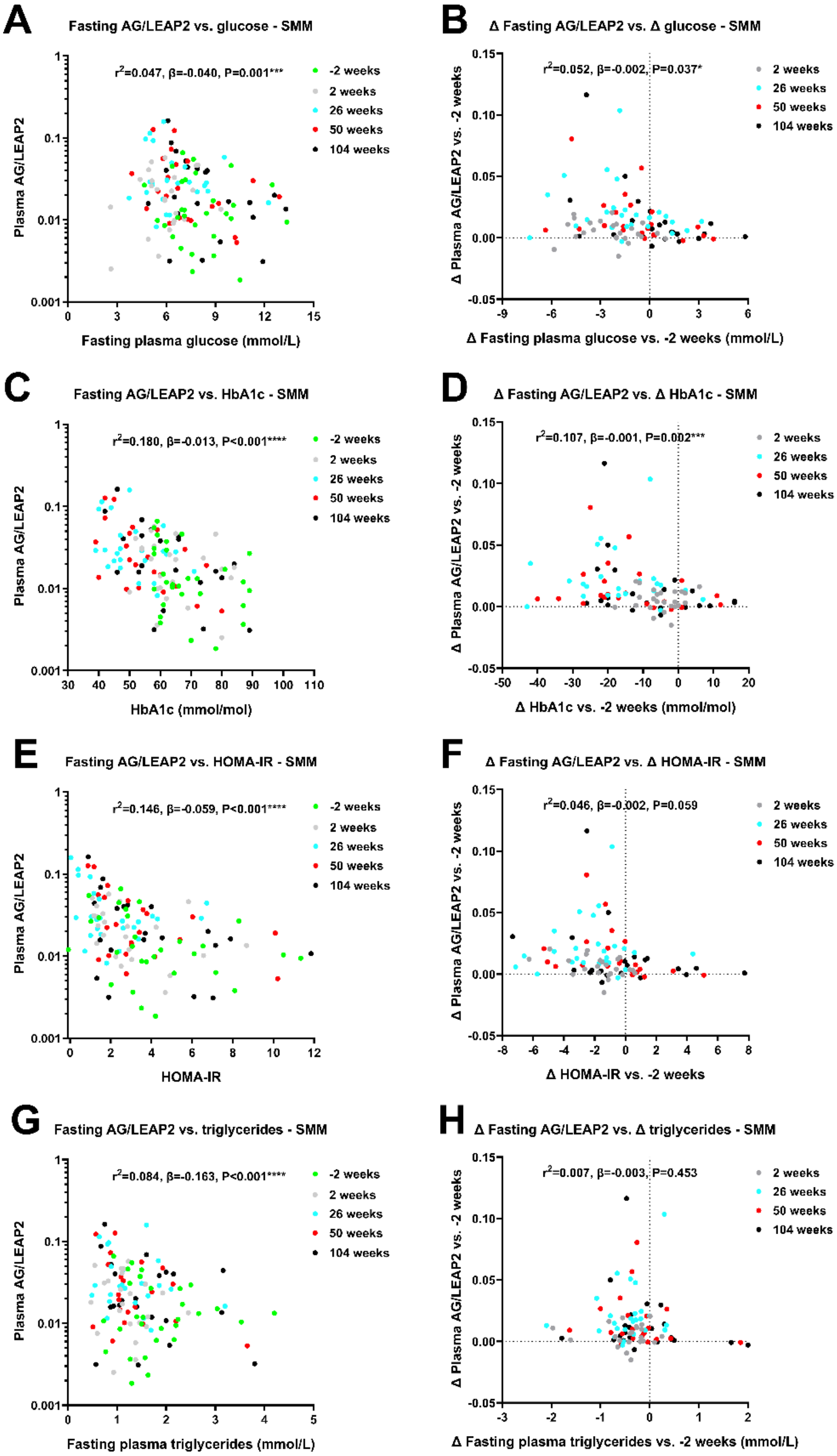

Relationships of (A,C,E,G) absolute (displayed on log10 y-axis) or (B,D,F,H) change from baseline (-2 weeks) in fasting plasma AG/LEAP2 molar ratio with (A,C,E,G) absolute or (B,D,F,H) change from baseline in (A,B) plasma glucose, (C,D) HbA1c, (E,F) HOMA-IR, (G,H) serum triglycerides, across weeks -2, 2, 26, 50 and 104 in SMM group, by linear mixed models reporting pseudo $r^2$ and $\beta$: *$P<0.05$, **$P<0.01$, ***$P<0.005$, ****$P<0.001$.

**Supplementary Figure S5. Relationships between absolute or changes in fasting plasma acyl ghrelin and metabolic parameters across visits in DJBL group.**

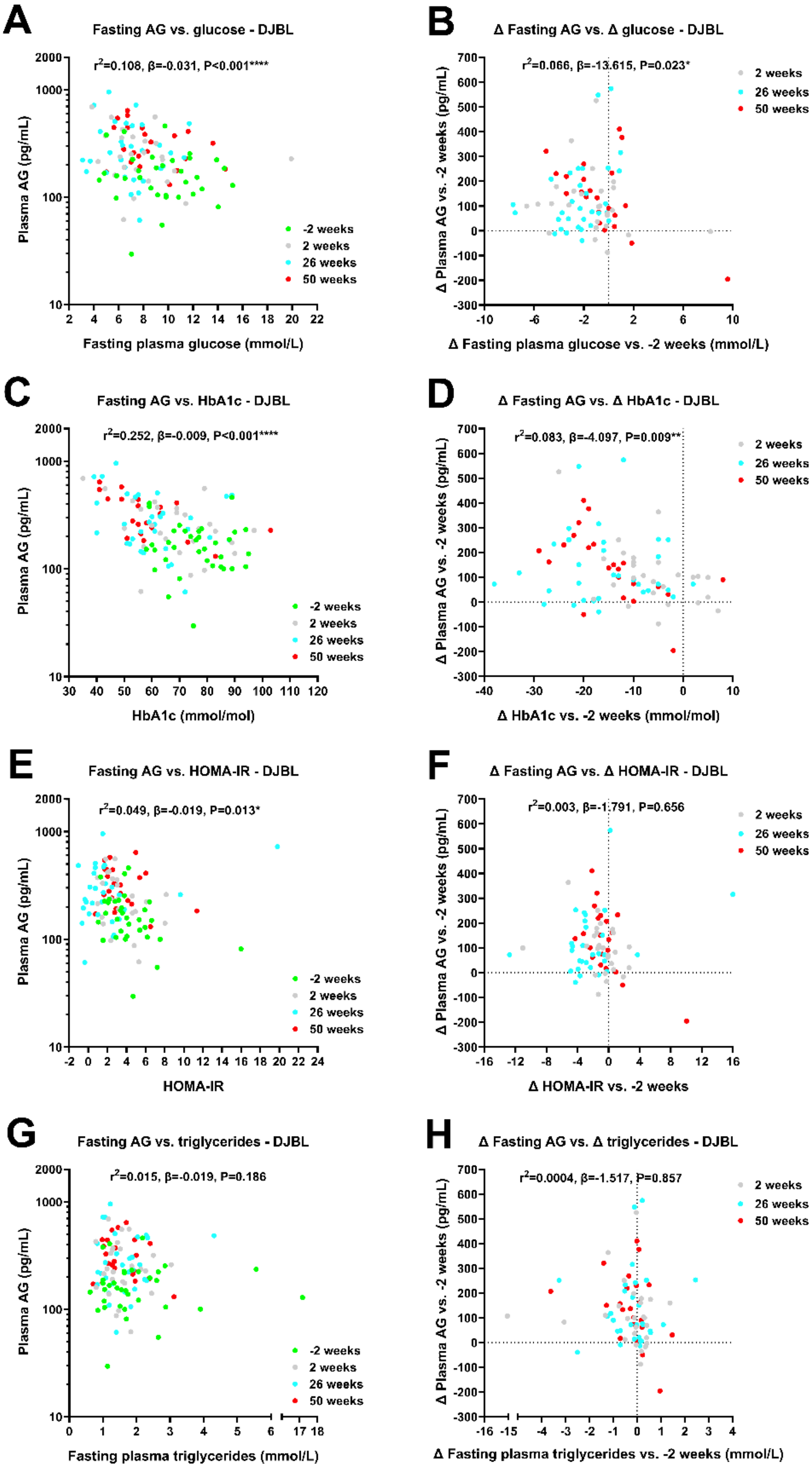

Relationships of (A,C,E,G) absolute (displayed on log10 y-axis) or (B,D,F,H) change from baseline (-2 weeks) in fasting plasma AG with (A,C,E,G) absolute or (B,D,F,H) change from baseline in (A,B) plasma glucose, (C,D) HbA1c, (E,F) HOMA-IR, (G,H) serum triglycerides, across weeks -2, 2, 26, 50 and 104 in DJBL group, by linear mixed models reporting pseudo $r^2$ and β: *P<0.05, **P<0.01, ***P<0.005, ****P<0.001.

**Supplementary Figure S6. Relationships between absolute or changes in fasting plasma acyl ghrelin/LEAP2 ratio and metabolic parameters across visits in DJBL group.**

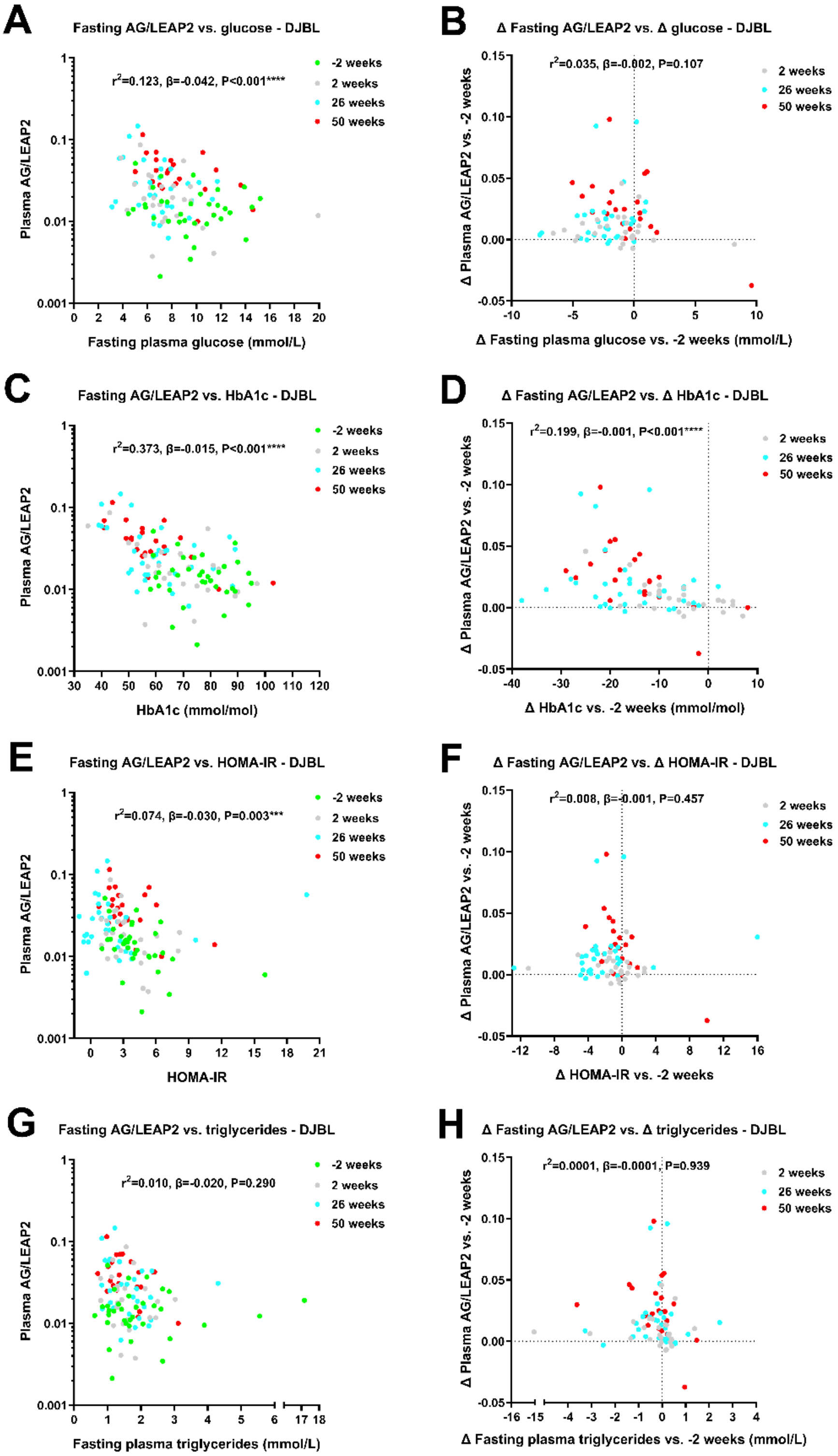

Relationships of (A,C,E,G) absolute (displayed on log10 y-axis) or (B,D,F,H) change from baseline (-2 weeks) in fasting plasma AG/LEAP2 molar ratio with (A,C,E,G) absolute or (B,D,F,H) change from baseline in (A,B) plasma glucose, (C,D) HbA1c, (E,F) HOMA-IR, (G,H) serum triglycerides, across weeks -2, 2, 26, 50 and 104 in DJBL group, by linear mixed models reporting pseudo $r^2$ and $\beta$: *$P<0.05$, **$P<0.01$, ***$P<0.005$, ****$P<0.001$.

### SUPPLEMENTARY TABLES

**Supplementary Table S1. Systematic review search strategy and eligibility criteria.**

| | | |
|---|---|---|
| *Search date* | 27th January 2026 | |
| *Databases searched* | PubMed, Embase, Web of Science, MEDLINE | |
| *Search terms* | | |
| PubMed (n=419) | Human[Species] AND ghrelin AND (longitudinal OR prospective OR predict* OR correlat*) AND ("weight change" OR (weight AND (regain OR maintenance)) OR "weight loss")<br>Limit to human and English language | |
| Embase (n=609) | Ghrelin.ti,ab. AND (longitudinal OR prospective OR predict* OR correlat*).ti,ab. AND ("weight change" OR (weight AND (regain OR maintenance)) OR "weight loss").ti,ab. AND exp human/<br>Limit to human and English language | |
| Web of Science (n=697) | TS=ghrelin AND TS=(longitudinal OR prospective OR predict* OR correlat*) AND TS=("weight change" OR "weight loss" OR (weight AND (regain OR maintenance))) NOT TS=(rat OR rats OR mouse OR mice OR murine)<br>Limit to human and English language | |
| MEDLINE (n=326) | (ghrelin and (longitudinal or prospective or predict* or correlat*) and ("weight change" or "weight loss" or (weight and (regain or maintenance)))).ti,ab. and exp Humans/<br>Limit to human and English language | |
| *Deduplication and screening* | Records were imported into Covidence systematic review software (Veritas Health Innovation, Melbourne, Australia; www.covidence.org).<br>Covidence identified and removed 988 duplicate records.<br>Titles and abstracts of remaining 1063 records were screened by a single reviewer against the eligibility criteria below.<br>Full texts of 53 potentially eligible records were retrieved and assessed; 39 were excluded, leaving 14 studies included in the final review (Supplementary Figure 1). | |
| *Eligibility criteria* | Include | Exclude |
| Population | Adults (age 18 years or older) with overweight or obesity | Animal studies; normal weight or underweight populations; children or adolescents |
| Intervention / Exposure | Weight loss induced by dietary intervention; no intervention (observational weight change); placebo | Bariatric surgery; pharmacological interventions (e.g. GLP-1 receptor agonists) |
| Comparator / Context | No restrictions | |

| | | |
|---|---|---|
| Outcome | Weight change without intervention; weight regain or maintenance after weight loss; measurement of plasma ghrelin (total, acyl or desacyl) in fasted, fed or pre-prandial state | No ghrelin measurement |
| Study characteristics | Longitudinal studies, prospective cohort studies, or secondary analysis of randomised controlled trials | |
| *Full-text exclusion reasons* | Of 53 full texts assessed, 39 were excluded for the following reasons: wrong outcomes (n=13), wrong intervention (n=7), wrong patient population (n=7), wrong setting (n=6), wrong study design (n=5), paediatric population (n=1). | |
| *Data extraction* | Data extracted from included studies comprised: study design, country, population characteristics (sample size, sex, age, BMI, presence of type 2 diabetes or other comorbidities, ethnicity), nature and duration of dietary intervention (calorie restriction, macronutrient composition, physical activity component, psychological support), ghrelin peptide assay (total, acyl or desacyl), blood collection method (protease inhibitor use, acidification, fasting or fed state), timepoint of ghrelin measurement (baseline, post-intervention or change), timepoint of weight outcome, covariates included in analysis, statistical method, direction of association, effect estimate (correlation coefficient or regression coefficient with confidence interval) and P value. Extracted data are presented in **Table 1**. | |

**Supplementary Table S2. Endobarrier clinical trial inclusion and exclusion criteria.**

| Inclusion Criteria |
| --- |
| 1. Male/female aged 18–65 years |
| 2. BMI 30-50 $kg/m^2$ |
| 3. Diagnosis of T2DM for at least one year, on oral glucose-lowering medications only |
| 4. HbA1c 7.7%–11.0% (equivalent to 58–97 mmol/mol) |
| Exclusion Criteria |
| Metabolic and Endocrine Conditions |
| 1. Evidence of absolute insulin deficiency (clinical assessment, long-standing T2DM, fasting plasma C-peptide <333 pmol/L) |
| 2. Current use of insulin |
| 3. Previous diagnosis with T1DM or a history of ketoacidosis |
| Gastrointestinal and Surgical History |
| 4. Requirement of non-steroidal anti-inflammatory drugs or anticoagulants |
| 5. Symptomatic gallstones or kidney stones at screening |
| 6. History of coagulopathy, upper gastrointestinal bleeding conditions such as oesophageal or gastric varices, congenital or acquired intestinal telangiectasia |
| 7. Previous gastrointestinal surgery that could affect ability to place the device or the function of the implant |
| 8. History or presence of active Helicobacter pylori (if subjects are randomised into the EndoBarrier arm and have a history or presence of active H. pylori tested at study visit 2, they can receive appropriate treatment and then subsequently enrolled into the study) |
| Organ Impairment |
| 9. Severe liver impairment (i.e. AST, ALT or GGT >4 times upper limit of the reference range) or kidney impairment (i.e. eGFR <45 mL/min/1.73 $m^2$) |
| Psychiatric and Autoimmune |
| 10. Severe depression, unstable emotional or psychological characteristics |
| 11. Definite or suspected systemic lupus erythematosus, scleroderma or other connective tissue disease family history or previous diagnosis |
| Hematology and Nutrition |
| 12. Current iron deficiency and/or iron deficiency anaemia |
| 13. Poor dental status, unable to chew food sufficiently |
| Compliance and Eligibility |
| 14.Language barrier, mental incapacity, unwillingness or inability to understand and complete questionnaires |
| 15.Females of childbearing potential who are pregnant, breastfeeding, or intend to become pregnant or are not using adequate reliable contraception |
| 16. Non-compliance with inclusion criteria |
| 17. Planned holidays up to 3 months following the EndoBarrier implant |
| fMRI subgroup only |
| 18. Current smokers |
| 19. Gluten or lactose intolerance |
| 20. Being vegan or vegetarian |

Summarised from previous published papers: Glaysher MA et al. BMJ Open 7:e018598, 2017; Ruban A et al. Efficacy and Mechanism Evaluation doi:10.3310/eme07060, 2020 (38,39).

**Supplementary Table S3. Effects of visit and group on anthropometrics and hormones across SMM and DJBL groups.**

| Dependent variable | Parameters | Weeks | Group | Weeks × Group | Dependent variable Δ | Parameters | Weeks | Group | Weeks × Group |
|---|---|---|---|---|---|---|---|---|---|
| **Body weight and composition** | | | | | | | | | |
| **Weight (kg)** | Numerator df | 4 | 1 | 4 | **Δ Weight (kg)** | Numerator df | 4 | 1 | 4 |
| | Denominator df | 221.259 | 64.044 | 221.259 | | Denominator df | 228.817 | 67.542 | 228.817 |
| | F | 68.636 | 1.931 | 4.513 | | F | 71.025 | 2.460 | 4.698 |
| | P value | **<0.001****** | 0.169 | **0.002***** | | P value | **<0.001****** | 0.121 | **0.001***** |
| **BMI ($kg/m^2$)** | Numerator df | 4 | 1 | 4 | **Δ BMI ($kg/m^2$)** | Numerator df | 4 | 1 | 4 |
| | Denominator df | 221.387 | 64.063 | 221.387 | | Denominator df | 229.987 | 67.787 | 229.987 |
| | F | 67.254 | 1.937 | 3.920 | | F | 69.648 | 3.909 | 4.203 |
| | P value | **<0.001****** | 0.169 | **0.004***** | | P value | **<0.001****** | 0.052 | **0.003***** |
| **% Body fat** | Numerator df | 4 | 1 | 4 | **Δ % Body fat** | Numerator df | 4 | 1 | 4 |
| | Denominator df | 49.402 | 60.030 | 49.576 | | Denominator df | 224.806 | 66.106 | 224.806 |
| | F | 40.196 | 2.181 | 1.696 | | F | 46.522 | 0.357 | 1.041 |
| | P value | **<0.001****** | 0.145 | 0.166 | | P value | **<0.001****** | 0.552 | 0.387 |
| | | | | | **Δ Weight (%)** | Numerator df | 4 | 1 | 4 |
| | | | | | | Denominator df | 228.895 | 67.241 | 228.895 |
| | | | | | | F | 80.393 | 2.006 | 4.597 |
| | | | | | | P value | **<0.001****** | 0.161 | **0.001***** |
| **Hormones** | | | | | | | | | |
| **$Log_{10}$ AG (pg/mL)** | Numerator df | 4 | 1 | 4 | **Δ AG (pg/mL)** | Numerator df | 4 | 1 | 4 |
| | Denominator df | 200.055 | 65.365 | 200.055 | | Denominator df | 211.457 | 70.190 | 211.457 |
| | F | 16.406 | 0.457 | 1.829 | | F | 12.947 | 3.638 | 2.755 |
| | P value | **<0.001****** | 0.501 | 0.125 | | P value | **<0.001****** | 0.061 | **0.029*** |
| **$Log_{10}$ AG/LEAP2 molar ratio** | Numerator df | 4 | 1 | 4 | **Δ AG/LEAP2 molar ratio** | Numerator df | 4 | 1 | 4 |
| | Denominator df | 200.423 | 65.233 | 200.423 | | Denominator df | 211.347 | 66.991 | 211.347 |
| | F | 27.262 | 0.171 | 2.203 | | F | 16.797 | 0.178 | 1.313 |
| | P value | **<0.001****** | 0.68 | 0.07 | | P value | **<0.001****** | 0.675 | 0.266 |

Table reports F statistic, degrees of freedom (df) for the main effects of weeks (-2, 2, 26, 50 and 104 within-participant factor) and group (DJBL vs. SMM between participant factor) on each dependent variable from linear mixed model analysis. Left columns show absolute values; right columns show change from baseline (week

-2). Fasting plasma LEAP2 was adjusted for sweet taste detection task performance prior to analysis (taste task performed in a subgroup at weeks −2, 2 and 26 only); plasma AG/LEAP2 molar ratio was calculated using adjusted plasma LEAP2 values. Fasting plasma AG and AG/LEAP2 molar ratio used $\log_{10}$-transformed values; and their corresponding change variables were untransformed.

P values in bold indicate statistical significance: *P<0.05, **P<0.01, ***P<0.005, ****P<0.001.

Abbreviations: Δ, change; AG, acyl ghrelin; DJBL, duodenal-jejunal bypass liner; SMM, standard medical management.

**Supplementary Table S4. Post-hoc comparisons of anthropometric and hormonal parameters within and between SMM and DJBL groups.**

| Dependent variable | Parameters | SMM | | | | DJBL | | | | Δ DJBL vs. SMM | | | | |
|---|---|---|---|---|---|---|---|---|---|---|---|---|---|---|
| | | **Δ 2 vs. −2 w** | **Δ 26 vs. −2 w** | **Δ 50 vs. −2 w** | **Δ 104 vs. −2 w** | **Δ 2 vs. −2 w** | **Δ 26 vs. −2 w** | **Δ 50 vs. −2 w** | **Δ 104 vs. −2 w** | **−2 w** | **2 w** | **26 w** | **50 w** | **104 w** |
| **BMI ($kg/m^2$)** | Mean difference | -1.643 | -2.764 | -2.776 | -2.024 | -1.953 | -3.751 | -4.237 | -1.752 | 2.061 | 1.750 | 1.074 | 0.600 | 2.333 |
| | SE | 0.340 | 0.350 | 0.354 | 0.369 | 0.313 | 0.320 | 0.344 | 0.354 | 1.158 | 1.159 | 1.164 | 1.172 | 1.179 |
| | P-value | **0.001***** | **0.001***** | **0.001***** | **0.001***** | **0.001***** | **0.001***** | **0.001***** | **0.001***** | 0.079 | 0.135 | 0.359 | 0.610 | 0.051 |
| | 95% CI Lower | -2.314 | -3.453 | -3.473 | -2.750 | -2.571 | -4.382 | -4.915 | -2.449 | -0.248 | -0.560 | -1.245 | -1.735 | -0.015 |
| | 95% CI Upper | -0.972 | -2.075 | -2.078 | -1.297 | -1.336 | -3.119 | -3.558 | -1.054 | 4.370 | 4.061 | 3.394 | 2.934 | 4.681 |
| **Δ Weight (%)** | Mean difference | -4.521 | -8.082 | -7.673 | -6.363 | -5.322 | -10.163 | -11.365 | -4.854 | | -0.801 | -2.080 | -3.691 | 1.509 |
| | SE | 0.863 | 0.883 | 0.894 | 0.928 | 0.793 | 0.809 | 0.864 | 0.887 | | 1.020 | 1.049 | 1.101 | 1.147 |
| | P-value | **0.001***** | **0.001***** | **0.001***** | **0.001***** | **0.001***** | **0.001***** | **0.001***** | **0.001***** | | 0.433 | **0.049*** | **0.001***** | 0.189 |
| | 95% CI Lower | -6.222 | -9.823 | -9.434 | -8.192 | -6.885 | -11.756 | -13.067 | -6.602 | | -2.812 | -4.148 | -5.860 | -0.750 |
| | 95% CI Upper | -2.820 | -6.342 | -5.913 | -4.534 | -3.759 | -8.570 | -9.662 | -3.105 | | 1.210 | -0.013 | -1.522 | 3.769 |
| **% Body Fat** | Mean difference | -1.172 | -4.086 | -4.305 | -3.850 | -0.136 | -3.933 | -5.173 | -3.521 | 1.644 | 2.681 | 1.798 | 0.776 | 1.973 |
| | SE | 0.353 | 0.547 | 0.719 | 0.660 | 0.337 | 0.512 | 0.701 | 0.656 | 1.085 | 1.255 | 1.482 | 1.468 | 1.361 |
| | P-value | **0.002***** | **0.001***** | **0.001***** | **0.001***** | 0.689 | **0.001***** | **0.001***** | **0.001***** | 0.135 | **0.037*** | 0.230 | 0.599 | 0.153 |
| | 95% CI Lower | -1.877 | -5.183 | -5.748 | -5.179 | -0.811 | -4.958 | -6.576 | -4.842 | -0.525 | 0.170 | -1.165 | -2.165 | -0.755 |
| | 95% CI Upper | -0.466 | -2.989 | -2.861 | -2.520 | 0.539 | -2.907 | -3.770 | -2.199 | 3.814 | 5.191 | 4.761 | 3.717 | 4.701 |
| **Δ % Body Fat** | Mean difference | -1.186 | -4.084 | -4.301 | -4.040 | -0.158 | -3.708 | -5.002 | -3.539 | | 1.028 | 0.376 | -0.702 | 0.501 |
| | SE | 0.606 | 0.618 | 0.625 | 0.649 | 0.572 | 0.577 | 0.620 | 0.628 | | 0.662 | 0.679 | 0.721 | 0.749 |
| | P-value | 0.051 | **<0.001****** | **<0.001****** | **<0.001****** | 0.783 | **<0.001****** | **<0.001****** | **<0.001****** | | 0.122 | 0.580 | 0.331 | 0.504 |
| | 95% CI Lower | -2.380 | -5.303 | -5.533 | -5.319 | -1.285 | -4.846 | -6.223 | -4.777 | | -0.276 | -0.961 | -2.121 | -0.973 |
| | 95% CI Upper | 0.007 | -2.865 | -3.068 | -2.762 | 0.969 | -2.570 | -3.781 | -2.301 | | 2.332 | 1.713 | 0.718 | 1.975 |
| **$\log_{10}$ AG (pg/mL)** | Mean difference | 0.091 | 0.199 | 0.141 | 0.068 | 0.204 | 0.232 | 0.277 | 0.052 | -0.007 | 0.106 | 0.025 | 0.129 | -0.024 |
| | SE | 0.048 | 0.047 | 0.049 | 0.049 | 0.045 | 0.042 | 0.048 | 0.047 | 0.077 | 0.081 | 0.079 | 0.084 | 0.083 |
| | P-value | 0.059 | **0.001***** | **0.005**** | 0.167 | **0.001***** | **0.001***** | **0.001***** | 0.273 | 0.923 | 0.194 | 0.748 | 0.125 | 0.775 |
| | 95% CI Lower | -0.003 | 0.106 | 0.043 | -0.029 | 0.115 | 0.149 | 0.182 | -0.041 | -0.160 | -0.055 | -0.131 | -0.036 | -0.188 |
| | 95% CI Upper | 0.186 | 0.292 | 0.238 | 0.166 | 0.294 | 0.315 | 0.372 | 0.146 | 0.145 | 0.266 | 0.182 | 0.294 | 0.141 |
| **Δ AG (pg/mL)** | Mean difference | 34.436 | 84.026 | 71.686 | 69.333 | 113.629 | 139.273 | 141.475 | 45.924 | | 79.193 | 55.247 | 69.789 | -23.409 |
| | SE | 26.351 | 26.024 | 27.109 | 27.100 | 24.851 | 23.275 | 26.297 | 25.903 | | 30.896 | 29.352 | 32.697 | 32.373 |
| | P-value | 0.193 | **0.001***** | **0.009**** | **0.011*** | **0.001***** | **0.001***** | **0.001***** | 0.078 | | **0.011*** | 0.061 | **0.034*** | 0.470 |
| | 95% CI Lower | -17.514 | 32.721 | 18.246 | 15.911 | 64.641 | 93.387 | 89.642 | -5.132 | | 18.325 | -2.592 | 5.384 | -87.177 |
| | 95% CI Upper | 86.385 | 135.331 | 125.126 | 122.756 | 162.617 | 185.159 | 193.308 | 96.981 | | 140.062 | 113.087 | 134.193 | 40.360 |
| **$\log_{10}$ AG/LEAP2 molar ratio** | Mean difference | 0.164 | 0.383 | 0.275 | 0.189 | 0.147 | 0.290 | 0.427 | 0.172 | 0.026 | 0.009 | -0.068 | 0.177 | 0.009 |
| | SE | 0.057 | 0.056 | 0.059 | 0.059 | 0.054 | 0.050 | 0.057 | 0.056 | 0.086 | 0.091 | 0.089 | 0.094 | 0.094 |
| | P-value | **0.005**** | **0.001***** | **0.001***** | **0.002***** | **0.007**** | **0.001***** | **0.001***** | **0.003***** | 0.765 | 0.919 | 0.445 | 0.062 | 0.923 |
| | 95% CI Lower | 0.051 | 0.272 | 0.159 | 0.073 | 0.041 | 0.190 | 0.314 | 0.061 | -0.145 | -0.171 | -0.243 | -0.009 | -0.176 |
| | 95% CI Upper | 0.276 | 0.494 | 0.391 | 0.305 | 0.254 | 0.389 | 0.540 | 0.283 | 0.196 | 0.190 | 0.107 | 0.364 | 0.194 |
| **Δ AG/LEAP2 molar ratio** | Mean difference | 0.006 | 0.022 | 0.016 | 0.014 | 0.008 | 0.019 | 0.026 | 0.010 | | 0.003 | -0.003 | 0.010 | -0.004 |
| | SE | 0.004 | 0.004 | 0.005 | 0.005 | 0.004 | 0.004 | 0.004 | 0.004 | | 0.005 | 0.005 | 0.005 | 0.005 |
| | P-value | 0.215 | **0.001***** | **0.001***** | **0.002***** | 0.051 | **0.001***** | **0.001***** | **0.020*** | | 0.592 | 0.583 | 0.064 | 0.449 |
| | 95% CI Lower | -0.003 | 0.013 | 0.007 | 0.005 | 0.000 | 0.011 | 0.017 | 0.002 | | -0.007 | -0.012 | -0.001 | -0.014 |
| | 95% CI Upper | 0.014 | 0.030 | 0.025 | 0.023 | 0.017 | 0.027 | 0.034 | 0.019 | | 0.013 | 0.007 | 0.020 | 0.006 |

Table presents post-hoc comparisons of anthropometric and hormonal parameters for main effects of weeks separately in SMM and DJBL groups (comparing difference between 2, 26, 50, 104 weeks and baseline -2 week visit) and main effect of group (comparing difference between SMM and DJBL groups at (-2, 2, 26, 50 and 104 week visits).

P values in bold indicate statistical significance: *$P<0.05$, **$P<0.01$, ***$P<0.005$, ****$P<0.001$.

Abbreviations: Δ, delta; AG, acyl ghrelin; DJBL, duodenal-jejunal bypass liner; HOMA-IR, homeostasis model assessment for insulin resistance; SMM, standard medical management.

**Supplementary Table S5. Lack of effect of sweet taste task on fasting plasma acyl ghrelin and AG/LEAP2 molar ratio across SMM and DJBL groups.**

| Dependent variable | Parameters | Weeks | Group | Sweet taste task | Weeks * Group | Weeks * Sweet taste task | Group * Sweet taste task | Group * Weeks * Sweet taste task |
|---|---|---|---|---|---|---|---|---|
| **AG** | Numerator df | 4 | 1 | 1 | 4 | 2 | 1 | 2 |
| | Denominator df | 205.775 | 64.898 | 244.000 | 205.775 | 198.358 | 244.000 | 198.358 |
| | F | 12.031 | 0.008 | 0.212 | 3.297 | 0.281 | 1.069 | 0.766 |
| | P-value | **<0.001****** | 0.928 | 0.646 | **0.012*** | 0.755 | 0.302 | 0.466 |
| **$Log_{10}$ AG** | Numerator df | 4 | 1 | 1 | 4 | 2 | 1 | 2 |
| | Denominator df | 204.995 | 63.479 | 244.000 | 204.995 | 197.084 | 244.000 | 197.084 |
| | F | 17.082 | 0.578 | 0.174 | 1.862 | 0.546 | 0.022 | 2.840 |
| | P-value | **<0.001****** | 0.45 | 0.677 | 0.118 | 0.58 | 0.881 | 0.061 |
| **Δ AG** | Numerator df | 4 | 1 | 1 | 4 | 2 | 1 | 2 |
| | Denominator df | 221.562 | 70.132 | 217.498 | 221.562 | 207.898 | 217.498 | 207.898 |
| | F | 12.511 | 4.409 | 0.251 | 2.710 | 0.357 | 0.006 | 0.642 |
| | P-value | **<0.001****** | **0.039*** | 0.617 | **0.031*** | 0.7 | 0.936 | 0.527 |
| **AG/LEAP2** | Numerator df | 4 | 1 | 1 | 4 | 2 | 1 | 2 |
| | Denominator df | 209.627 | 65.216 | 199.641 | 209.627 | 199.641 | 199.641 | 199.641 |
| | F | 15.149 | 0.112 | 0.479 | 1.193 | 0.403 | 1.466 | 0.776 |
| | P-value | **<0.001****** | 0.739 | 0.489 | 0.315 | 0.669 | 0.227 | 0.462 |
| **$Log_{10}$ AG/LEAP2** | Numerator df | 4 | 1 | 1 | 4 | 2 | 1 | 2 |
| | Denominator df | 207.673 | 65.061 | 198.957 | 207.673 | 198.957 | 198.957 | 198.957 |
| | F | 26.515 | 0.142 | 0.084 | 1.789 | 0.676 | 0.003 | 2.633 |
| | P-value | **<0.001****** | 0.708 | 0.773 | 0.132 | 0.51 | 0.957 | 0.074 |
| **Δ AG/LEAP2** | Numerator df | 4 | 1 | 1 | 4 | 2 | 1 | 2 |
| | Denominator df | 222.483 | 68.128 | 207.823 | 222.483 | 207.823 | 207.823 | 207.823 |
| | F | 15.858 | 0.097 | 0.160 | 1.163 | 0.329 | 0.449 | 0.750 |
| | P-value | **<0.001****** | 0.756 | 0.69 | 0.328 | 0.72 | 0.504 | 0.474 |

Table presents F statistic, degrees of freedom (df) and P values from linear mixed model for main effects of weeks, group and sweet taste task, and their interactions, for each dependent variable (fasting absolute plasma AG, $log_{10}$ plasma AG, change in plasma AG, plasma AG/LEAP2 molar ratio, $log_{10}$ plasma AG/LEAP2 molar ratio, and change in plasma AG/LEAP2 molar ratio) between SMM and DJBL groups. Within-participant factors include visits at weeks −2, 2, 26, 50 and 104. Between-participant factors include group (DJBL vs. SMM) and sweet taste detection task (at weeks −2, 2, 26, weeks).

P values in bold indicate statistical significance: *P<0.05, **P<0.01, ***P<0.005, ****P<0.001.

Abbreviations: AG, acyl ghrelin; DJBL, duodenal-jejunal bypass liner; SMM, standard medical management.

**Supplementary Table S6. Non-parametric sensitivity analysis for variables with non-normal linear mixed model residuals in SMM and DJBL groups.**

| Dependent variable | SMM - Wilcoxon P-value | | | | DJBL - Wilcoxon P-value | | | | DJBL vs. SMM - Mann-Whitney P-value | | | |
|---|---|---|---|---|---|---|---|---|---|---|---|---|
| | **Δ 2 vs. −2 w** | **Δ 26 vs. −2 w** | **Δ 50 vs. −2 w** | **Δ 104 vs. −2 w** | **Δ 2 vs. −2 w** | **Δ 26 vs. −2 w** | **Δ 50 vs. −2 w** | **Δ 104 vs. −2 w** | **2 w** | **26 w** | **50 w** | **104 w** |
| **Δ AG** | **0.011*** | **0.001***** | **0.026*** | 0.167 | **0.001***** | **0.001***** | **0.001***** | **0.024*** | **0.017*** | 0.394 | 0.054 | 0.454 |
| **Δ AG/LEAP2** | **0.006**** | **0.001***** | **0.001***** | **0.001***** | **0.001***** | **0.001***** | **0.001***** | **0.004***** | 0.698 | 0.260 | **0.037*** | 0.874 |

Table presents a non-parametric sensitivity analysis for changes in hormones whose LMM residuals violated the assumption of normality. Within-group comparisons used one-sample Wilcoxon Signed-Rank test to assess change from baseline (week −2) to each subsequent timepoint, reported separately for SMM and DJBL groups. Between-group comparisons used Mann-Whitney U test to compare SMM and DJBL at each timepoint.

P values in bold indicate statistical significance: *P<0.05, **P<0.01, ***P<0.005, ****P<0.001.

Abbreviations: AG, acyl ghrelin; DJBL, duodenal-jejunal bypass liner; SMM, standard medical management.

### Supplementary Table S7. Influence of body composition and glucose metabolism on fasting plasma AG and AG/LEAP2 ratio across visits in SMM group.

| Dependent variable | Independent variable | $r^2$ | df | F | P-value | β | β SEM | 95% CI of β | β units |
|---|---|---|---|---|---|---|---|---|---|
| **$Log_{10}$ AG (pg/mL)** | **BMI** | 0.116 | 1, 120.0 | 17.177 | **<0.001****** | -0.033 | 0.008 | -0.048, -0.017 | per $kg/m^2$ |
| | **% Body fat** | 0.054 | 1, 119.4 | 5.621 | **0.019*** | -0.010 | 0.004 | -0.019, -0.002 | per % |
| | **Glucose** | 0.016 | 1, 100.8 | 5.142 | **0.025*** | -0.021 | 0.009 | -0.040, -0.003 | per mmol/L |
| | **HOMA-IR** | 0.070 | 1, 105.2 | 18.475 | **<0.001****** | -0.037 | 0.009 | -0.054, -0.020 | per unit |
| | **HbA1c** | 0.067 | 1, 103.3 | 20.454 | **<0.001****** | -0.007 | 0.002 | -0.010, -0.004 | per mmol/mol |
| | **Triglycerides** | 0.037 | 1, 114.4 | 7.285 | **0.008**** | -0.098 | 0.036 | -0.170, -0.026 | per mmol/L |
| **Δ AG (pg/mL)** | **% Δ Weight** | 0.360 | 1, 86.2 | 45.502 | **<0.001****** | -12.441 | 1.844 | -16.107, -8.774 | pg/mL per % |
| | **% Δ Body fat** | 0.089 | 1, 91.0 | 9.924 | **0.002***** | -9.642 | 3.061 | -15.722, -3.562 | pg/mL per % |
| | **Δ Glucose** | 0.024 | 1, 91.0 | 2.101 | 0.151 | -7.256 | 5.006 | -17.199, 2.688 | pg/mL per mmol/L |
| | **Δ HOMA-IR** | 0.073 | 1, 85.8 | 6.112 | **0.015*** | -12.523 | 5.065 | -22.593, -2.453 | pg/mL per unit |
| | **Δ HbA1c** | 0.066 | 1, 91.0 | 6.617 | **0.012*** | -2.522 | 0.981 | -4.470, -0.575 | pg/mL per mmol/mol |
| | **Δ Triglycerides** | 0.018 | 1, 84.5 | 1.423 | 0.236 | -25.697 | 21.545 | -68.537, 17.143 | pg/mL per mmol/L |
| **$Log_{10}$ AG/LEAP2 molar ratio** | **BMI** | 0.236 | 1, 120.0 | 36.113 | **<0.001****** | -0.057 | 0.009 | -0.075, -0.038 | per $kg/m^2$ |
| | **% Body fat** | 0.132 | 1, 110.2 | 13.050 | **<0.001****** | -0.019 | 0.005 | -0.030, -0.009 | per % |
| | **Glucose** | 0.047 | 1, 104.9 | 11.123 | **0.001***** | -0.040 | 0.012 | -0.064, -0.016 | per mmol/L |
| | **HOMA-IR** | 0.146 | 1, 112.1 | 29.550 | **<0.001****** | -0.059 | 0.011 | -0.080, -0.037 | per unit |
| | **HbA1c** | 0.180 | 1, 107.4 | 47.577 | **<0.001****** | -0.013 | 0.002 | -0.017, -0.009 | per mmol/mol |
| | **Triglycerides** | 0.084 | 1, 118.0 | 12.895 | **<0.001****** | -0.163 | 0.045 | -0.253, -0.073 | per mmol/L |
| **Δ AG/LEAP2 molar ratio** | **% Δ Weight** | 0.477 | 1, 75.1 | 73.657 | **<0.001****** | -0.003 | 0.000 | -0.003, -0.002 | ratio per % |
| | **% Δ Body fat** | 0.221 | 1, 91.0 | 25.947 | **<0.001****** | -0.003 | 0.001 | -0.004, -0.002 | ratio per % |
| | **Δ Glucose** | 0.052 | 1, 85.8 | 4.510 | **0.037*** | -0.002 | 0.001 | -0.004, 0.000 | ratio per mmol/L |
| | **Δ HOMA-IR** | 0.046 | 1, 78.3 | 3.672 | 0.059 | -0.002 | 0.001 | -0.004, 0.000 | ratio per unit |
| | **Δ HbA1c** | 0.107 | 1, 91.0 | 10.601 | **0.002***** | -0.001 | 0.000 | -0.001, 0.000 | ratio per mmol/mol |
| | **Δ Triglycerides** | 0.007 | 1, 77.5 | 0.569 | 0.453 | -0.003 | 0.004 | -0.010, 0.005 | ratio per mmol/L |

Table presents separate linear mixed models for each covariate (absolute: BMI, % body fat, fasting plasma glucose, HOMA-IR, HbA1c, serum triglycerides; delta from baseline (-2 weeks): % change in weight, change in % body fat, fasting plasma glucose, fasting HOMA-IR, HbA1c, fasting serum triglycerides) as a fixed effect, with participant as a random effect, examining associations with fasting plasma AG and AG/LEAP2 ratio across weeks −2 to 104 as absolute values or change from baseline (-2 weeks) in SMM group. $r^2$ = marginal pseudo-$R^2$ from each model. To convert plasma glucose from mmol/L to mg/dL multiply by 18; to convert serum triglycerides from mmol/L to mg/dL multiply by 88.57; to convert HbA1c (mmol/mol) to (%) use the formula: % = (0.09148 x mmol/mol) + 2.15.

P values in bold indicate statistical significance: *P<0.05, **P<0.01, ***P<0.005, ****P<0.001.

Abbreviations: Δ, change; AG, acyl ghrelin; BMI, body mass index; HOMA-IR, homeostasis model assessment for insulin resistance; SMM, standard medical management.

**Supplementary Table S8. Influence of body composition and glucose metabolism on fasting plasma AG and AG/LEAP2 ratio across visits in DJBL group.**

| Dependent variable | Independent variable | $r^2$ | df | F | P-value | β parameter | β SEM | 95% CI of β | β units |
|---|---|---|---|---|---|---|---|---|---|
| **$Log_{10}$ AG (pg/mL)** | **BMI** | 0.290 | 1, 67.2 | 30.966 | **<0.001****** | -0.029 | 0.005 | -0.039, -0.019 | log10(pg/mL) per $kg/m^2$ |
| | **% Body fat** | 0.112 | 1, 47.4 | 8.306 | **0.006**** | -0.010 | 0.004 | -0.017, -0.003 | log10(pg/mL) per % |
| | **Glucose** | 0.108 | 1, 111.0 | 13.114 | **<0.001****** | -0.031 | 0.009 | -0.048, -0.014 | log10(pg/mL) per mmol/L |
| | **HOMA-IR** | 0.049 | 1, 106.0 | 6.371 | **0.013*** | -0.019 | 0.008 | -0.035, -0.004 | log10(pg/mL) per unit |
| | **HbA1c** | 0.252 | 1, 110.0 | 33.760 | **<0.001****** | -0.009 | 0.002 | -0.012, -0.006 | log10(pg/mL) per mmol/mol |
| | **Triglycerides** | 0.015 | 1, 110.0 | 1.772 | 0.186 | -0.019 | 0.014 | -0.048, 0.009 | log10(pg/mL) per mmol/L |
| **Δ AG (pg/mL)** | **% Δ Weight** | 0.075 | 1, 73.3 | 7.328 | **0.008**** | -8.211 | 3.033 | -14.256, -2.166 | pg/mL per % |
| | **% Δ Body fat** | 0.054 | 1, 55.7 | 5.570 | **0.022*** | -11.152 | 4.725 | -20.619, -1.686 | pg/mL per % |
| | **Δ Glucose** | 0.066 | 1, 77.0 | 5.353 | **0.023*** | -13.615 | 5.885 | -25.333, -1.897 | pg/mL per mmol/L |
| | **Δ HOMA-IR** | 0.003 | 1, 68.9 | 0.200 | 0.656 | -1.791 | 4.002 | -9.775, 6.194 | pg/mL per unit |
| | **Δ HbA1c** | 0.083 | 1, 78.0 | 7.101 | **0.009**** | -4.097 | 1.537 | -7.157, -1.036 | pg/mL per mmol/mol |
| | **Δ Triglycerides** | 0.0004 | 1, 66.0 | 0.033 | 0.857 | -1.517 | 8.394 | -18.276, 15.242 | pg/mL per mmol/L |
| **$Log_{10}$ AG/LEAP2 molar ratio** | **BMI** | 0.354 | 1, 70.0 | 41.753 | **<0.001****** | -0.044 | 0.007 | -0.057, -0.030 | log10(ratio) per $kg/m^2$ |
| | **% Body fat** | 0.218 | 1, 45.3 | 17.846 | **<0.001****** | -0.020 | 0.005 | -0.029, -0.010 | log10(ratio) per % |
| | **Glucose** | 0.123 | 1, 110.7 | 14.790 | **<0.001****** | -0.042 | 0.011 | -0.063, -0.020 | log10(ratio) per mmol/L |
| | **HOMA-IR** | 0.074 | 1, 107.7 | 9.570 | **0.003***** | -0.030 | 0.010 | -0.050, -0.011 | log10(ratio) per unit |
| | **HbA1c** | 0.373 | 1, 110.8 | 60.205 | **<0.001****** | -0.015 | 0.002 | -0.019, -0.011 | log10(ratio) per mmol/mol |
| | **Triglycerides** | 0.010 | 1, 110.0 | 1.129 | 0.290 | -0.020 | 0.019 | -0.057, 0.017 | log10(ratio) per mmol/L |
| **Δ AG/LEAP2 molar ratio** | **% Δ Weight** | 0.233 | 1, 74.7 | 26.327 | **<0.001****** | -0.002 | 0.0004 | -0.003, -0.001 | ratio per % |
| | **% Δ Body fat** | 0.184 | 1, 54.4 | 21.073 | **<0.001****** | -0.003 | 0.001 | -0.005, -0.002 | ratio per % |
| | **Δ Glucose** | 0.035 | 1, 74.1 | 2.655 | 0.107 | -0.002 | 0.001 | -0.003, 0.000 | ratio per mmol/L |
| | **Δ HOMA-IR** | 0.008 | 1, 70.3 | 0.559 | 0.457 | -0.001 | 0.001 | -0.002, 0.001 | ratio per unit |
| | **Δ HbA1c** | 0.199 | 1, 77.2 | 19.058 | **<0.001****** | -0.001 | 0.0002 | -0.002, -0.001 | ratio per mmol/mol |
| | **Δ Triglycerides** | 0.0001 | 1, 70.2 | 0.006 | 0.939 | -0.0001 | 0.001 | -0.003, 0.003 | ratio per mmol/L |

Table presents separate linear mixed models for each covariate (absolute: BMI, % body fat, fasting plasma glucose, HOMA-IR, HbA1c, serum triglycerides; delta from baseline (-2 weeks): % change in weight, change in % body fat, fasting plasma glucose, fasting HOMA-IR, HbA1c, fasting serum triglycerides) as a fixed effect, with participant as a random effect, examining associations with fasting plasma AG and AG/LEAP2 ratio across weeks −2 to 50 (when DJBL explanted) as absolute values or change from baseline (-2 weeks) in DJBL group. $r^2$ = marginal pseudo-$R^2$ from each model. To convert plasma glucose from mmol/L to mg/dL multiply by 18; to convert serum triglycerides from mmol/L to mg/dL multiply by 88.57; to convert HbA1c (mmol/mol) to (%) use the formula: % = (0.09148 x mmol/mol) + 2.15.

P values in bold indicate statistical significance: *P<0.05, **P<0.01, ***P<0.005, ****P<0.001.

Abbreviations: Δ, change; AG, acyl ghrelin; BMI, body mass index; DJBL, duodenal-jejunal bypass liner; HOMA-IR, homeostasis model assessment for insulin resistance.

**Supplementary Table S9. Participant characteristics at baseline and 50 week visits for weight regain prediction cohort.**

| Variable | Parameter | All | SMM | DJBL | SMM vs. DJBL | |
|---|---|---|---|---|---|---|
| | | | | | **Test statistic** | **P** |
| **N** | | 40 | 20 | 20 | | |
| **Female** | n (%) | 20 (50.0%) | 9 (45.0%) | 11 (55.0%) | $\chi^2$ 0.40 | 0.527 |
| **Age (years)** | Mean ± SD | 52.8 ± 6.6 | 52.8 ± 6.1 | 52.9 ± 7.3 | t 0.05 | 0.963 |
| | Range | 33.0 - 64.0 | 41.0 - 64.0 | 33.0 - 64.0 | | |
| **White ethnicity** | n (%) | 27 (67.5%) | 12 (60.0%) | 15 (75.0%) | $\chi^2$ 1.03 | 0.311 |
| **Weight (kg)** | Mean ± SD | 105.5 ± 15.0 | 103.7 ± 13.1 | 107.3 ± 16.8 | t 0.77 | 0.447 |
| | Range | 80.6 - 153.3 | 80.6 - 132.0 | 85.0 - 153.3 | | |
| **BMI ($kg/m^2$)** | Mean ± SD | 36.6 ± 4.7 | 35.5 ± 3.7 | 37.6 ± 5.4 | t 1.44 | 0.157 |
| | Range | 29.9 - 50.6 | 30.6 - 42.9 | 29.9 - 50.6 | | |
| **Body fat (%)** | Median [IQR] | 41.5 [30.2, 47.4] | 36.0 [30.3, 46.5] | 45.0 [31.4, 47.7] | U 220 | 0.399 |
| | Range | 26.6 - 56.3 | 26.6 - 52.5 | 26.7 - 56.3 | | |
| **Fasting glucose (mmol/L)** | Mean ± SD | 8.80 ± 2.59 | 8.23 ± 2.20 | 9.37 ± 2.87 | t 1.41 | 0.166 |
| | Range | 4.66 - 14.53 | 4.66 - 13.36 | 4.83 - 14.53 | | |
| **Fasting insulin (mU/L)** | Mean ± SD | 10.92 ± 5.83 | 11.58 ± 6.58 | 10.22 ± 5.01 | t -0.72 | 0.474 |
| | Range | -0.21 - 24.09 | -0.21 - 24.09 | 3.74 - 22.90 | | |
| **HOMA-IR** | Median [IQR] | 3.75 [2.82, 5.25] | 3.46 [2.65, 5.37] | 3.81 [2.98, 4.82] | U 201 | 0.768 |
| | Range | -0.08 - 11.34 | -0.08 - 11.34 | 1.31 - 7.53 | | |
| **Fasting triglycerides (mmol/L)** | Median [IQR] | 1.60 [1.27, 2.21] | 1.55 [1.29, 2.21] | 1.67 [1.20, 2.29] | U 202 | 0.968 |
| | Range | 0.73 - 5.56 | 0.73 - 3.53 | 1.00 - 5.56 | | |
| **HbA1c (mmol/mol)** | Median [IQR] | 69.0 [62.0, 82.2] | 66.5 [62.0, 80.2] | 74.0 [65.8, 82.2] | U 235 | 0.350 |
| | Range | 58.0 - 95.0 | 58.0 - 89.0 | 59.0 - 95.0 | | |
| **Baseline AG (pg/mL)** | Median [IQR] | 164.3 [118.8, 261.8] | 155.1 [108.1, 339.2] | 170.5 [133.7, 227.1] | U 221 | 0.579 |
| | Range | 25.0 - 485.6 | 25.0 - 485.6 | 54.9 - 460.0 | | |
| **Baseline LEAP2 (ng/mL)** | Median [IQR] | 16.8 [14.1, 18.9] | 18.0 [14.0, 20.9] | 15.9 [14.3, 17.6] | U 177 | 0.547 |
| | Range | 9.3 - 29.7 | 9.3 - 24.9 | 10.0 - 29.7 | | |
| **Baseline AG/LEAP2 molar ratio** | Median [IQR] | 0.013 [0.010, 0.026] | 0.012 [0.008, 0.027] | 0.015 [0.011, 0.019] | U 227 | 0.473 |
| | Range | 0.002 - 0.051 | 0.002 - 0.046 | 0.003 - 0.051 | | |
| **BMI at 50 weeks ($kg/m^2$)** | Mean ± SD | 32.9 ± 4.1 | 32.5 ± 3.9 | 33.4 ± 4.4 | t 0.66 | 0.512 |
| | Range | 25.6 - 41.4 | 26.9 - 41.4 | 25.6 - 41.2 | | |
| **Δ BMI −2 to 50 weeks ($kg/m^2$)** | Median [IQR] | -3.05 [-4.20, -1.82] | -2.60 [-3.92, -1.10] | -3.85 [-4.87, -2.70] | U 123 | **0.038*** |
| | Range | -14.00 - -0.30 | -14.00 - -0.30 | -10.50 - -1.10 | | |
| **50 weeks AG (pg/mL)** | Mean ± SD | 297.2 ± 162.6 | 263.3 ± 177.5 | 331.2 ± 142.5 | t 1.33 | 0.191 |
| | Range | 50.9 - 697.3 | 50.9 - 697.3 | 130.7 - 639.3 | | |
| **Δ AG −2 to 50 weeks (pg/mL)** | Mean ± SD | 98.6 ± 130.9 | 64.5 ± 122.2 | 132.7 ± 133.3 | t 1.69 | 0.100 |
| | Range | -195.5 - 376.9 | -118.7 - 318.7 | -195.5 - 376.9 | | |
| **Δ AG −2 to 50 weeks (%)** | Mean ± SD | 0.753 ± 0.808 | 0.591 ± 0.789 | 0.915 ± 0.815 | t 1.28 | 0.210 |
| | Range | -0.516 - 2.502 | -0.376 - 2.016 | -0.516 - 2.502 | | |
| **50 weeks LEAP2 (ng/mL)** | Median [IQR] | 12.1 [9.3, 15.2] | 11.8 [9.2, 15.6] | 12.4 [10.2, 14.5] | U 199 | 0.989 |
| | Range | 5.2 - 25.9 | 6.8 - 21.8 | 5.2 - 25.9 | | |
| **Δ LEAP2 −2 to 50 weeks (ng/mL)** | Mean ± SD | -4.28 ± 5.24 | -4.23 ± 3.31 | -4.32 ± 6.74 | t -0.05 | 0.959 |
| | Range | -17.23 - 10.23 | -9.25 - 4.59 | -17.23 - 10.23 | | |
| **Δ LEAP2 −2 to 50 weeks (%)** | Median [IQR] | -0.275 [-0.367, -0.115] | -0.300 [-0.364, -0.119] | -0.275 [-0.441, -0.071] | U 194 | 0.882 |
| | Range | -0.715 - 0.786 | -0.518 - 0.273 | -0.715 - 0.786 | | |
| **50 weeks AG/LEAP2 molar ratio** | Median [IQR] | 0.030 [0.016, 0.048] | 0.021 [0.013, 0.040] | 0.036 [0.027, 0.051] | U 268 | 0.068 |
| | Range | 0.005 - 0.127 | 0.005 - 0.127 | 0.010 - 0.115 | | |
| **Δ AG/LEAP2 molar ratio −2 to 50 weeks** | Median [IQR] | 0.012 [0.006, 0.027] | 0.008 [0.004, 0.021] | 0.022 [0.010, 0.036] | U 276 | **0.041*** |
| | Range | -0.037 - 0.098 | -0.002 - 0.080 | -0.037 - 0.098 | | |
| **Δ AG/LEAP2 molar ratio −2 to 50 weeks (%)** | Median [IQR] | 1.20 [0.31, 2.25] | 0.87 [0.23, 1.89] | 1.58 [0.66, 2.44] | U 245 | 0.229 |
| | Range | -0.73 - 11.30 | -0.14 - 3.87 | -0.73 - 11.30 | | |
| **Δ Weight 50–104 weeks (kg)** | Mean ± SD | 3.72 ± 5.26 | 1.22 ± 3.99 | 6.22 ± 5.27 | t 3.38 | **0.002***** |
| | Range | -6.20 - 18.10 | -6.20 - 10.10 | -2.70 - 18.10 | | |
| **Δ Weight change 50–104 weeks (%)** | Mean ± SD | 3.96 ± 5.32 % | 1.46 ± 4.53 % | 6.45 ± 4.95 % | t 3.33 | **0.002***** |
| | Range | -6.13 - 15.41 % | -6.13 - 11.72 % | -2.66 - 15.41 % | | |

Continuous variables denoted as mean ± SD if normally distributed, or median and interquartile range (IQR) if not; categorical variables as n (%). Fasting plasma glucose, serum insulin, HOMA-IR, and plasma LEAP2 were adjusted for completion of sweet taste detection task (performed in taste subgroup at weeks −2, 2, and 26 only). Baseline refers to values at -2 weeks, which includes age, BMI, % body fat, fasting plasma glucose, serum insulin and triglycerides, HbA1c and HOMA-IR. To convert plasma glucose from mmol/L to mg/dL multiply by 18; to convert serum insulin from mU/L to pmol/L multiply by 6.94; to convert serum triglycerides from mmol/L to mg/dL multiply by 88.57; to convert HbA1c (mmol/mol) to (%) use the formula: % = (0.09148 x mmol/mol) + 2.15.

P values in bold indicate statistical significance: *$P<0.05$, **$P<0.01$, ***$P<0.005$, ****$P<0.001$.

Abbreviations: AG, acyl ghrelin; BMI, body mass index; DJBL, duodenal-jejunal bypass liner; HbA1c, glycated hemoglobin A1c; HOMA-IR, homeostasis model assessment for insulin resistance; IQR, interquartile range; SD, standard deviation; SMM, standard medical management; T2DM, type 2 diabetes mellitus.

### Supplementary Table S10. Fasting hormonal predictors of weight change from weeks 50 to 104 in DJBL group.

| Dependent variables | Time (week) | Weight change 50–104 weeks (kg) | | | | | | | Weight change 50–104 weeks (%) | | | | | | |
|---|---|---|---|---|---|---|---|---|---|---|---|---|---|---|---|
| | | β (95%CI) | Std β | adjusted $R^2$ | Hormone P | Age P | Female P | Baseline BMI P | β (95%CI) | Std β | adjusted $R^2$ | Hormone P | Age P | Female P | Baseline BMI P |
| **LEAP2** | 50 | -0.434 (-0.846, -0.022) | -0.386 | 0.455 | **0.040*** | 0.217 | 0.790 | **0.005** | -0.453 (-0.862, -0.043) | -0.429 | 0.389 | **0.033*** | 0.132 | 0.294 | **0.045** |
| **Δ LEAP2** | -2 to 50 | -0.178 (-0.496, 0.140) | -0.227 | 0.335 | 0.253 | 0.331 | 0.918 | **0.009** | -0.212 (-0.526, 0.103) | -0.288 | 0.264 | 0.172 | 0.210 | 0.419 | 0.057 |
| **Δ LEAP2 (%)** | -2 to 50 | -0.045 (-0.098, 0.008) | -0.330 | 0.402 | 0.090 | 0.243 | 0.817 | **0.005** | -0.049 (-0.102, 0.003) | -0.384 | 0.340 | 0.064 | 0.146 | 0.323 | **0.042** |
| **AG** | 50 | 0.019 (0.006, 0.032) | 0.510 | 0.546 | **0.009**** | 0.882 | 0.801 | **<0.001** | 0.019 (0.005, 0.032) | 0.537 | 0.468 | **0.010*** | 0.657 | 0.280 | **0.012** |
| **Δ AG** | -2 to 50 | 0.019 (0.005, 0.032) | 0.471 | 0.544 | **0.009**** | 0.578 | 0.843 | **0.002** | 0.020 (0.007, 0.033) | 0.529 | 0.506 | **0.006**** | 0.396 | 0.285 | **0.023** |
| **Δ AG (%)** | -2 to 50 | 0.027 (0.004, 0.050) | 0.413 | 0.483 | **0.026*** | 0.486 | 0.682 | **0.009** | 0.030 (0.008, 0.052) | 0.491 | 0.462 | **0.011*** | 0.323 | 0.205 | 0.075 |
| **AG/LEAP2** | 50 | 117.470 (52.842, 182.099) | 0.561 | 0.636 | **0.001***** | 0.379 | 0.907 | **<0.001** | 120.688 (56.910, 184.465) | 0.613 | 0.599 | **0.001***** | 0.224 | 0.281 | **0.003** |
| **Δ AG/LEAP2** | -2 to 50 | 101.667 (38.951, 164.383) | 0.516 | 0.594 | **0.004***** | 0.246 | 0.856 | **<0.001** | 107.859 (47.492, 168.226) | 0.582 | 0.575 | **0.002***** | 0.129 | 0.263 | **0.007** |
| **Δ AG/LEAP2 (%)** | -2 to 50 | 0.005 (-0.003, 0.012) | 0.238 | 0.342 | 0.223 | 0.406 | 0.794 | **0.010** | 0.006 (-0.002, 0.013) | 0.309 | 0.283 | 0.135 | 0.273 | 0.315 | 0.069 |

In the DJBL group alone (n=20), absolute plasma LEAP2 at 50 weeks was significantly correlated negatively, while absolute plasma AG and AG/LEAP2 molar ratio at 50 weeks, and increases in AG and AG/LEAP2 ratio from -2 to 50 weeks, significantly correlated positively with weight regain from 50 to 104 weeks.

Results are presented as unstandardised regression coefficients (β) with 95% confidence intervals (CI) and P values from multiple linear regression models, with each predictor entered individually after adjusting for age, sex, and baseline BMI (n=20). Standardised β coefficients and adjusted $R^2$ are also reported. Baseline values are those measured at week 50; within-trial changes (Δ) and percentage changes (Δ %) are calculated from week −2 to 50. Positive β values indicate that higher predictor values are associated with greater weight regain; negative values indicate association with greater weight loss. P values for individual covariates (age, sex, and baseline BMI) are shown in the additional columns to the right of each model. Normality of model residuals was confirmed by Shapiro-Wilk tests in all models (P=0.105–0.986). P values in bold indicate statistical significance (P<0.05). For hormonal predictor: *P<0.05, **P<0.01, ***P<0.005, ****P<0.001.

Abbreviations: AG, acyl ghrelin (pg/mL); BMI, body mass index; CI, confidence interval; DJBL, duodenal-jejunal bypass liner; LEAP2, liver-expressed antimicrobial peptide 2 (ng/mL); Std, standardised.

### Supplementary Table S11. Fasting hormonal predictors of weight change from week 50 to 104 in SMM group.

| Dependent variables | Time (week) | Weight change 50–104 weeks (kg) | | | | | | | Weight change 50–104 weeks (%) | | | | | | |
|---|---|---|---|---|---|---|---|---|---|---|---|---|---|---|---|
| | | β (95%CI) | Std β | adjusted $R^2$ | Hormone P | Age P | Female P | Baseline BMI P | β (95%CI) | Std β | adjusted $R^2$ | Hormone P | Age P | Female P | Baseline BMI P |
| **LEAP2** | 50 | -0.359 (-0.749, 0.030) | -0.456 | 0.108 | 0.068 | 0.257 | 0.355 | 0.386 | -0.400 (-0.844, 0.044) | -0.448 | 0.099 | 0.074 | 0.252 | 0.373 | 0.492 |
| **Δ LEAP2** | -2 to 50 | 0.268 (-0.409, 0.944) | 0.222 | -0.071 | 0.412 | 0.136 | 0.429 | 0.928 | 0.352 (-0.410, 1.113) | 0.257 | -0.054 | 0.341 | 0.123 | 0.427 | 0.914 |
| **Δ LEAP2 (%)** | -2 to 50 | 0.007 (-0.118, 0.132) | 0.033 | -0.121 | 0.908 | 0.200 | 0.507 | 0.765 | 0.014 (-0.128, 0.156) | 0.058 | -0.119 | 0.836 | 0.188 | 0.514 | 0.906 |
| **AG** | 50 | 0.010 (-0.002, 0.023) | 0.456 | 0.069 | 0.100 | 0.086 | 0.880 | 0.536 | 0.012 (-0.002, 0.026) | 0.481 | 0.090 | 0.081 | 0.078 | 0.922 | 0.642 |
| **Δ AG** | -2 to 50 | 0.015 (0.000, 0.030) | 0.456 | 0.131 | 0.054 | 0.073 | 0.385 | 0.665 | 0.018 (0.001, 0.035) | 0.488 | 0.167 | **0.037*** | 0.063 | 0.385 | 0.796 |
| **Δ AG (%)** | -2 to 50 | 0.017 (-0.011, 0.044) | 0.331 | -0.010 | 0.217 | 0.174 | 0.388 | 0.909 | 0.020 (-0.011, 0.051) | 0.352 | 0.005 | 0.187 | 0.168 | 0.391 | 0.762 |
| **AG/LEAP2** | 50 | 91.301 (28.543, 154.058) | 0.661 | 0.316 | **0.007**** | 0.039 | 0.707 | 0.171 | 107.478 (38.047, 176.909) | 0.686 | 0.350 | **0.005**** | 0.033 | 0.737 | 0.210 |
| **Δ AG/LEAP2** | -2 to 50 | 153.769 (69.116, 238.421) | 0.719 | 0.439 | **0.002***** | 0.036 | 0.639 | 0.124 | 182.039 (90.360, 273.719) | 0.751 | 0.489 | **<0.001****** | 0.027 | 0.664 | 0.148 |
| **Δ AG/LEAP2 (%)** | -2 to 50 | 0.008 (-0.011, 0.026) | 0.227 | -0.065 | 0.386 | 0.232 | 0.444 | 0.860 | 0.009 (-0.011, 0.030) | 0.244 | -0.056 | 0.350 | 0.230 | 0.452 | 0.998 |

In the SMM alone group (n=20), only absolute and increase in plasma AG/LEAP2 ratio were significantly correlated with weight regain, with absolute AG showing a similar trend, likely related to their lower range of weight regain.

Results are presented as unstandardised regression coefficients (β) with 95% confidence intervals (CI) and P values from multiple linear regression models, with each predictor entered individually after adjusting for age, sex, and baseline BMI (n=20). Standardised β coefficients and adjusted $R^2$ are also reported. Baseline values are those measured at week 50; within-trial changes (Δ) and percentage changes (Δ%) are calculated from week −2 to 50. Positive β values indicate that higher predictor values are associated with greater weight regain; negative values indicate association with greater weight loss. P values for individual covariates (age, sex, and baseline BMI) are shown in the additional columns to the right of each model. Normality of model residuals was confirmed by Shapiro-Wilk tests in all models (P=0.288–0.971). P values in bold indicate statistical significance (P<0.05). For hormonal predictor: *P<0.05, **P<0.01, ***P<0.005, ****P<0.001.

Abbreviations: AG, acyl ghrelin (pg/mL); BMI, body mass index; CI, confidence interval; LEAP2, liver-expressed antimicrobial peptide 2 (ng/mL); SMM, standard medical management; Std, standardised.

**Supplementary Table S12. Concurrent relationships between hormonal and weight changes from week 50 to 104 in SMM and DJBL groups.**

| Dependent variable | Weight change 50–104 weeks (kg) | | | | | | | Weight change 50–104 weeks (%) | | | | | | |
|---|---|---|---|---|---|---|---|---|---|---|---|---|---|---|
| | **β (95% CI)** | **Std β** | **adjusted $R^2$** | **Hormone P** | **Age P** | **Female P** | **Baseline BMI P** | **β (95% CI)** | **Std β** | **adjusted $R^2$** | **Hormone P** | **Age P** | **Female P** | **Baseline BMI P** |
| **SMM** | | | | | | | | | | | | | | |
| **Δ LEAP2** | 0.157 (−0.411, 0.725) | 0.178 | -0.115 | 0.563 | 0.184 | 0.385 | 0.630 | 0.176 (−0.470, 0.822) | 0.176 | -0.114 | 0.568 | 0.182 | 0.403 | 0.721 |
| **Δ AG** | 0.013 (−0.004, 0.029) | 0.423 | 0.045 | 0.119 | 0.172 | 0.470 | 0.363 | 0.015 (−0.003, 0.034) | 0.447 | 0.069 | 0.097 | 0.165 | 0.487 | 0.407 |
| **Δ AG/LEAP2** | 109.804 (−79.432, 299.040) | 0.308 | -0.029 | 0.234 | 0.228 | 0.624 | 0.664 | 136.149 (−76.642, 348.939) | 0.335 | -0.005 | 0.192 | 0.224 | 0.659 | 0.753 |
| **DJBL** | | | | | | | | | | | | | | |
| **Δ LEAP2** | 0.203 (−0.667, 1.074) | 0.114 | 0.289 | 0.625 | 0.459 | 0.928 | **0.016** | 0.279 (−0.594, 1.151) | 0.167 | 0.186 | 0.504 | 0.304 | 0.584 | 0.077 |
| **Δ AG** | −0.036 (−0.063, −0.009) | -0.525 | 0.541 | **0.013*** | 0.974 | 0.248 | **0.006** | −0.038 (−0.064, −0.011) | -0.594 | 0.498 | **0.008**** | 0.821 | 0.602 | 0.054 |
| **Δ AG/LEAP2** | −153.694 (−262.918, −44.470) | -0.494 | 0.562 | **0.009**** | 0.500 | 0.348 | **0.001** | −164.905 (−270.522, −59.289) | -0.565 | 0.533 | **0.005**** | 0.314 | 0.810 | **0.008** |

Results are presented as unstandardised regression coefficients (β) with 95% confidence intervals (CI) and P values from multiple linear regression models, with each hormonal change (from week 50 to 104) entered individually after adjusting for age, sex, and baseline BMI. Analyses were performed separately in the SMM and DJBL groups (n=19 per group) as prior interaction testing indicated that the association between hormonal changes and weight change from week 50 to 104 differed significantly between intervention groups: for absolute weight change (kg), Δ AG × DJBL P=0.008 and Δ AG/LEAP2 ratio × DJBL P=0.046; for percentage weight change (%), Δ AG × DJBL P=0.002 and Δ AG/LEAP2 ratio × DJBL P = 0.017; Δ LEAP2 × DJBL interaction was non-significant (P=0.951 for kg, P=0.923 for %). Interaction models were adjusted for age, sex, and baseline BMI. Standardised β coefficients and adjusted $R^2$ are also reported. P values for individual covariates (age, sex, baseline BMI) are shown in additional columns. Δ denotes absolute change from week 50 to 104. Positive β values indicate that greater weight regain is associated with greater hormone increase; negative β values indicate that greater weight regain is associated with greater hormonal decrease. Normality of model residuals was confirmed by Shapiro-Wilk tests in all 12 models (P range: 0.250-0.965).

P values in bold indicate statistical significance (P<0.05). For hormonal predictor: *P<0.05, **P<0.01, ***P<0.005, ****P<0.001.

Abbreviations: Δ, change: AG, acyl ghrelin (pg/mL); BMI, body mass index; CI, confidence interval; DJBL, duodenal-jejunal bypass liner; LEAP2, liver-expressed antimicrobial peptide 2 (ng/mL); SMM, standard medical management.

**Supplementary Table S13. Relationships of fasting hunger and appetite ratings with fasting plasma AG and AG/LEAP2 ratio in SMM group.**

| Dependent variable | Independent variable | Model | $r^2$ | df | F | P | β | β SEM | 95% CI of β | β units | Adjustment |
|---|---|---|---|---|---|---|---|---|---|---|---|
| **Hunger (VAS, mm)** | **$Log_{10}$ AG** | Unadjusted | 0.001 | 1, 61.0 | 0.078 | 0.781 | -2.566 | 9.192 | -20.946, 15.815 | mm per log10(pg/mL) | |
| | | Adjusted | 0.018 | 1, 63.8 | 3E-04 | 0.986 | -0.164 | 9.238 | -18.619, 18.292 | mm per log10(pg/mL) | Taste P=0.345; glucose β=1.629, P=0.187 |
| | **$Log_{10}$ AG/LEAP2** | Unadjusted | 0.002 | 1, 78.9 | 0.205 | 0.652 | -3.584 | 7.908 | -19.325, 12.156 | mm per log10(ratio) | |
| | | Adjusted | 0.018 | 1, 75.9 | 0.016 | 0.901 | -1.009 | 8.071 | -17.083, 15.066 | mm per log10(ratio) | Taste P=0.344; glucose β=1.595, P=0.206 |
| **Δ Hunger (VAS, mm)** | **Δ AG** | Unadjusted | 0.001 | 1, 83.6 | 0.054 | 0.817 | 0.007 | 0.030 | -0.053, 0.067 | mm per pg/mL | |
| | | Adjusted | 0.035 | 1, 83.4 | 0.043 | 0.836 | 0.006 | 0.030 | -0.053, 0.065 | mm per pg/mL | Taste P=0.287; glucose β=3.077, P=0.059 |
| | **Δ AG/LEAP2** | Unadjusted | 0.003 | 1, 86.0 | 0.307 | 0.581 | 95.157 | 171.602 | -245.977, 436.290 | mm per ratio unit | |
| | | Adjusted | 0.039 | 1, 84.0 | 0.614 | 0.435 | 131.772 | 168.148 | -202.608, 466.152 | mm per ratio unit | Taste P=0.302; glucose β=3.255, **P=0.048** |
| **Appetite (VAS, mm)** | **$Log_{10}$ AG** | Unadjusted | 0.003 | 1, 66.7 | 0.216 | 0.644 | -3.215 | 6.921 | -17.031, 10.600 | mm per log10(pg/mL) | |
| | | Adjusted | 0.012 | 1, 67.1 | 0.074 | 0.787 | -1.892 | 6.968 | -15.800, 12.016 | mm per log10(pg/mL) | Taste P=0.510; glucose β=0.915, P=0.311 |
| | **$Log_{10}$ AG/LEAP2** | Unadjusted | 0.003 | 1, 84.5 | 0.248 | 0.620 | -2.936 | 5.899 | -14.666, 8.794 | mm per log10(ratio) | |
| | | Adjusted | 0.011 | 1, 79.8 | 0.059 | 0.808 | -1.473 | 6.049 | -13.512, 10.565 | mm per log10(ratio) | Taste P=0.494; glucose β=0.895, P=0.331 |
| **Δ Appetite (VAS, mm)** | **Δ AG** | Unadjusted | 0.001 | 1, 86.0 | 0.081 | 0.776 | 0.007 | 0.024 | -0.041, 0.055 | mm per pg/mL | |
| | | Adjusted | 0.030 | 1, 84.0 | 0.043 | 0.836 | 0.005 | 0.024 | -0.042, 0.052 | mm per pg/mL | Taste P=0.172; glucose β=1.774, P=0.176 |
| | **Δ AG/LEAP2** | Unadjusted | 0.010 | 1, 86.0 | 1.019 | 0.316 | 137.563 | 136.302 | -133.397, 408.523 | mm per ratio unit | |
| | | Adjusted | 0.041 | 1, 84.0 | 1.395 | 0.241 | 158.705 | 134.350 | -108.465, 425.875 | mm per ratio unit | Taste P=0.188; glucose β=2.007, P=0.128 |

Table presents separate linear mixed models for each independent variable (absolute: fasting plasma $log_{10}$ AG and AG/LEAP2 molar ratio; delta from baseline (-2 weeks): fasting plasma AG and AG/LEAP2 molar ratio) as a fixed effect, with participant as a random effect, examining associations with fasting hunger and composite appetite ratings across weeks −2 to 104 as absolute values or change from baseline (-2 weeks) in SMM group, without or with sweet taste task (performed in sub-set at weeks -2, 2 and 26 weeks) and fasting plasma glucose as-covariates. Plasma LEAP2 was adjusted for sweet taste detection task prior to analysis.

$r^2$ = marginal pseudo-$R^2$ from each model. P-values in bold indicate $P<0.05$.

Abbreviations: Δ, change; AG, acyl ghrelin; VAS, visual analogue scale; SMM, standard medical management.

**Supplementary Table S14. Relationships of fasting hunger and appetite ratings with fasting plasma AG and AG/LEAP2 ratio in DJBL group.**

| Dependent variable | Independent variable | Model | $r^2$ | df | F | P | β | β SEM | 95% CI of β | β units | Adjustment |
|---|---|---|---|---|---|---|---|---|---|---|---|
| **Hunger (VAS, mm)** | **$Log_{10}$ AG** | Unadjusted | 0.013 | 1, 104.5 | 2.079 | 0.152 | -12.873 | 8.927 | -30.575, 4.829 | mm per log10(pg/mL) | |
| | | Adjusted | 0.071 | 1, 108.0 | 0.149 | 0.700 | -3.721 | 9.637 | -22.823, 15.382 | mm per log10(pg/mL) | Taste P=0.642; glucose β=2.291, **P=0.014** |
| | **$Log_{10}$ AG/LEAP2** | Unadjusted | 0.004 | 1, 104.1 | 0.673 | 0.414 | -5.700 | 6.945 | -19.472, 8.073 | mm per log10(ratio) | |
| | | Adjusted | 0.077 | 1, 108.0 | 0.123 | 0.727 | 2.696 | 7.694 | -12.555, 17.947 | mm per log10(ratio) | Taste P=0.586; glucose β=2.557, **P=0.006** |
| **Δ Hunger (VAS, mm)** | **Δ AG** | Unadjusted | 0.0002 | 1, 76.0 | 0.014 | 0.906 | -0.002 | 0.020 | -0.043, 0.038 | mm per pg/mL | |
| | | Adjusted | 0.075 | 1, 73.0 | 0.160 | 0.690 | 0.009 | 0.021 | -0.034, 0.051 | mm per pg/mL | Taste P=0.058; glucose β=2.047, P=0.073 |
| | **Δ AG/LEAP2** | Unadjusted | 0.0002 | 1, 76.0 | 0.014 | 0.905 | 14.011 | 116.981 | -218.977, 246.999 | mm per ratio unit | |
| | | Adjusted | 0.073 | 1, 73.0 | 0.014 | 0.905 | 15.931 | 132.388 | -247.918, 279.780 | mm per ratio unit | Taste P=0.067; glucose β=1.929, P=0.092 |
| **Appetite (VAS, mm)** | **$Log_{10}$ AG** | Unadjusted | 0.011 | 1, 106.7 | 1.663 | 0.200 | -9.398 | 7.288 | -23.846, 5.049 | mm per log10(pg/mL) | |
| | | Adjusted | 0.069 | 1, 108.0 | 0.112 | 0.738 | -2.637 | 7.874 | -18.245, 12.972 | mm per log10(pg/mL) | Taste P=0.426; glucose β=1.648, **P=0.029** |
| | **$Log_{10}$ AG/LEAP2** | Unadjusted | 0.001 | 1, 106.4 | 0.211 | 0.647 | -2.609 | 5.674 | -13.858, 8.639 | mm per log10(ratio) | |
| | | Adjusted | 0.080 | 1, 108.0 | 0.517 | 0.474 | 4.519 | 6.286 | -7.942, 16.979 | mm per log10(ratio) | Taste P=0.350; glucose β=1.950, **P=0.010** |
| **Δ Appetite (VAS, mm)** | **Δ AG** | Unadjusted | 0.0002 | 1, 76.0 | 0.013 | 0.908 | 0.002 | 0.017 | -0.031, 0.035 | mm per pg/mL | |
| | | Adjusted | 0.061 | 1, 73.0 | 0.479 | 0.491 | 0.012 | 0.018 | -0.023, 0.047 | mm per pg/mL | Taste P=0.246; glucose β=1.860, P=0.051 |
| | **Δ AG/LEAP2** | Unadjusted | 0.002 | 1, 74.5 | 0.156 | 0.694 | 37.850 | 95.877 | -153.166, 228.865 | mm per ratio unit | |
| | | Adjusted | 0.058 | 1, 73.0 | 0.343 | 0.560 | 64.301 | 109.727 | -154.383, 282.986 | mm per ratio unit | Taste P=0.308; glucose β=1.826, P=0.057 |

Table presents separate linear mixed models for each independent variable (absolute: fasting plasma $log_{10}$ AG and AG/LEAP2 molar ratio; delta from baseline (-2 weeks): fasting plasma AG and AG/LEAP2 molar ratio) as a fixed effect, with participant as a random effect, examining associations with fasting hunger and composite appetite ratings across weeks −2 to 50 as absolute values or change from baseline (-2 weeks) in DJBL group, without or with sweet taste task (performed in sub-set at weeks -2, 2 and 26 weeks) and fasting plasma glucose as-covariates. Plasma LEAP2 was adjusted for sweet taste detection task prior to analysis.

$r^2$ = marginal pseudo-$R^2$ from each model. P-values in bold indicate $P<0.05$.

Abbreviations: Δ, change; AG, acyl ghrelin; VAS, visual analogue scale; DJBL, duodenal-jejunal bypass liner.
